# A proof-of-principle genetic investigation on regional ¹⁸F-FDG-PET measures in a cohort of French memory clinic outpatients reports an association of TMEM132D

**DOI:** 10.64898/2026.12.07.26369832

**Authors:** Hema Sekhar Reddy Rajula, Shantanab Das, Matthew Johnson, Vincent Bouteloup, Cyril Pottier, Marc Joliot, Carlos Cruchaga, Stephanie Debette, Genevieve Chene, Carole Dufouil, Aniket Mishra

## Abstract

Biomarkers are central to de-risking drug development for Alzheimer’s disease (AD). Genome-wide association studies (GWAS) of amyloid and tau biomarkers have identified loci that point to candidate therapeutic pathways, but genetic studies of regional cerebral glucose metabolism measured by ¹⁸F-FDG-PET remain scarce. We studied 120 regional ¹⁸F-FDG-PET measures in French memory clinic outpatients without dementia at the time of imaging (MEMENTO, N = 1,467) and followed up the associations in participants with mild cognitive impairment from ADNI (N = 375). Using three genetic instruments (*APOE-ε2* and *APOE-ε4* dosages and a genetic risk score derived from 75 non-APOE AD risk loci), we found that higher AD genetic risk was associated with lower metabolism in the right hippocampus and in the left and right angular gyri. GWAS of these three measures identified no genome-wide significant locus in MEMENTO. The strongest left angular gyrus signal was an intronic *TMEM132D* variant (rs73155236-G; P = 4.7 × 10⁻⁷), which was nominally replicated in ADNI (P = 0.01) and gave a suggestive association in the meta-analysis of both cohorts (P = 9.6 × 10⁻⁸). The lead variant and its eight proxies (r² ≥ 0.8) lie in intron 3 of *TMEM132D*, in a region that carries neuron-specific enhancer marks and contacts the *TMEM132D* promoter in human cortical neurons; sequence-based modeling (AlphaGenome-2) also predicted this contact. This proof-of-principle study suggests that the *TMEM132D* locus may influence glucose metabolism in the left angular gyrus, a hypothesis that requires replication in larger multi-cohort GWAS with harmonized imaging phenotypes.

## INTRODUCTION

Dementia affected an estimated 57 million people worldwide in 2019, and Alzheimer’s disease (AD) is its most common cause.^1^ Biomarkers have become central to AD research and drug development, where they are used for diagnosis, disease staging, trial enrichment and as surrogate endpoints.^2^ In the biological framework of AD, amyloid-β pathology (A) is measured by amyloid-PET or by low cerebrospinal fluid (CSF) Aβ42 or Aβ42/40 ratio; tau pathology (T) by tau-PET or elevated CSF phosphorylated tau; and neurodegeneration or neuronal injury (N) by structural MRI, CSF total tau or ¹⁸F-fluorodeoxyglucose PET (¹⁸F-FDG-PET).^3,4^ Among these, ¹⁸F-FDG-PET measures regional cerebral glucose metabolism, which reflects neuronal and synaptic activity. It shows a characteristic temporoparietal and posterior cingulate pattern of hypometabolism in AD, tracks cognitive decline more closely than amyloid burden, and has been proposed as an outcome measure in disease-modifying trials.^3^ While genome-wide association studies on biomarkers of AD including amyloid-PET, tau-PET and CSF or plasma Aβ and tau, are gaining traction and identified loci beyond *APOE*, such as *BCHE*, *RBFOX1*, *SORL1* and *GMNC*, that point to candidate biological pathways and potential therapeutic targets.^5–13^ In contrast, genetic studies of ¹⁸F-FDG-PET remain scarce. Two GWAS in ADNI examined the rate of metabolic decline in a composite of pre-selected AD-related regions^14,15^ in samples that included participants with AD dementia. To our knowledge, no study has examined regional ¹⁸F-FDG-PET measures across the brain in a memory clinic population without dementia, in whom metabolic differences may reflect early neurodegenerative processes. Genetic determinants of regional glucose metabolism in such populations could point to pathways that contribute to neurodegeneration independently of, or downstream from, amyloid and tau, and thus to candidate targets for slowing it. To address this gap, we conducted a proof-of-principle genetic study of regional ¹⁸F-FDG-PET measures in 1,467 memory clinic outpatients without dementia from the French MEMENTO cohort. In a sample of this size, GWAS of all 120 regional measures defined by the AAL2 atlas^16^ would be underpowered and carry a heavy multiple-testing burden. We therefore first tested associations between AD genetic risk (*APOE-ε2* and *APOE-ε4* dosages and a non-APOE genetic risk score) and the 120 regional measures to prioritize regions whose metabolism is influenced by AD susceptibility. We then performed GWAS of the prioritized measures, followed up the lead variants in participants with mild cognitive impairment from ADNI, and meta-analyzed both cohorts. Finally, we characterized the strongest locus, at *TMEM132D*, by integrating linkage disequilibrium, quantitative trait loci, brain cell type-specific chromatin and chromatin-interaction maps, and sequence-based predictions. The study design is summarized in **Fig. 1**.

**Figure 1.**
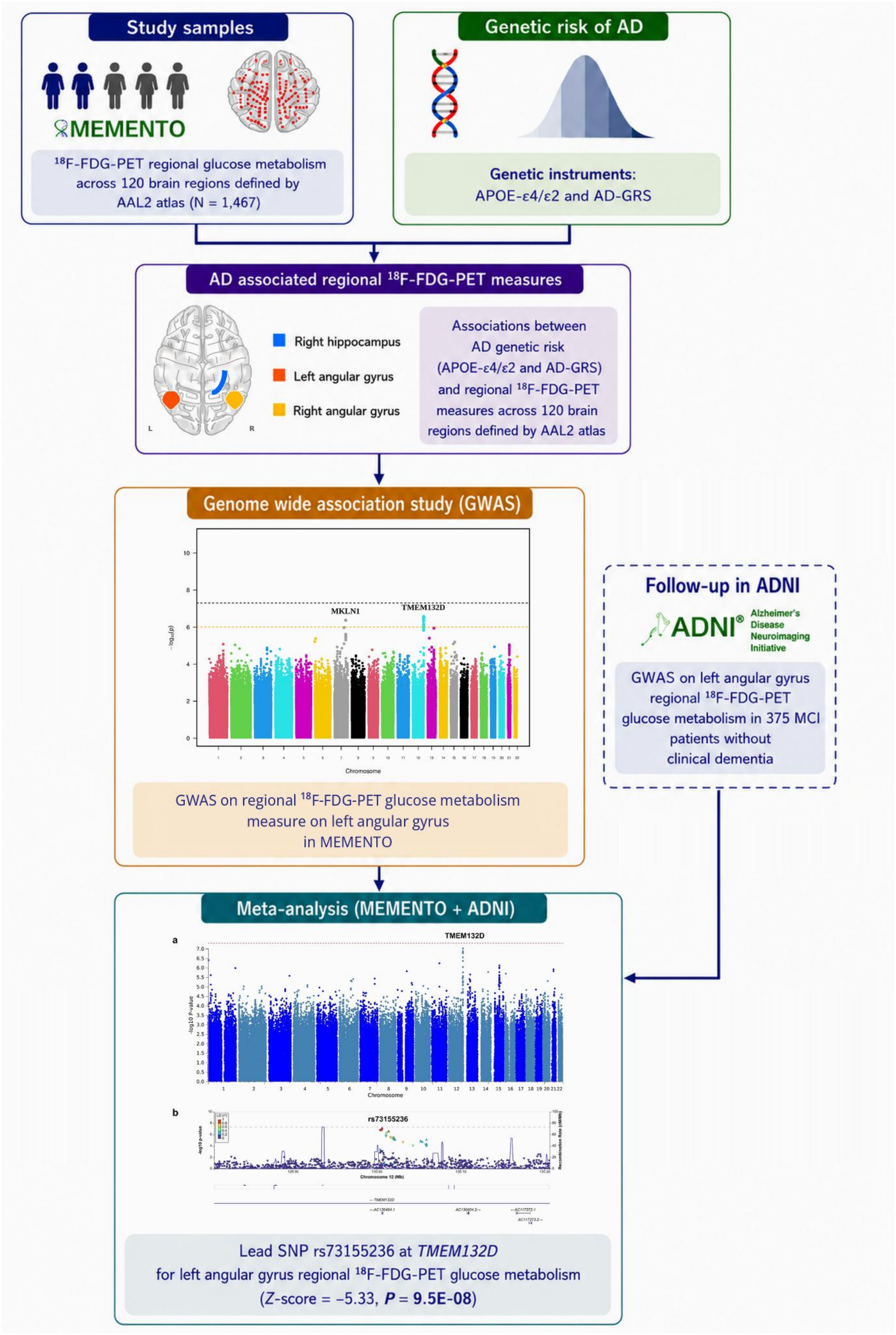
Overview of Study Design.

## METHODS

### Sample description

MEMENTO is a prospective cohort study of French memory clinic outpatients that enrolled 2,323 participants with cognitive complaints but no dementia at baseline between April 2011 and June 2014.^17^ Participants had either isolated subjective cognitive complaints (SCC) or mild cognitive impairment (MCI; defined as test performance 1.5 SD below age, sex and education-level norms) while not demented (Clinical Dementia Rating [CDR] <1). All participants provided written informed consent and local ethics committee approved the study protocol (“Comité de Protection des Personnes Sud-Ouest et Outre Mer III”; approval number 2010-A01394-35).

### ¹⁸F-FDG-PET Neuroimaging

Brain MRI was acquired in all MEMENTO participants, whereas baseline ¹⁸F-FDG-PET imaging was optional and available for 1,467 participants. Neuroimaging acquisition and preprocessing were coordinated by the Center for Automated Treatment of Images (CATI) as previously described.^18^ Images underwent MRI coregistration, partial volume correction, spatial normalization to Montreal Neurological Institute (MNI) space, and intensity normalization. Regional cerebral glucose metabolism was quantified across 120 brain regions defined by the AAL2 atlas.^16^ We applied inverse normal transformation to each regional ¹⁸F-FDG-PET measure to account for non-normality and improve the robustness of the association analysis. Detailed image acquisition and preprocessing procedures are provided in the Supplementary Methods.

### Genotyping, quality control, and imputation

DNA samples were genotyped using the Illumina Global Screening Array (GSA). Standard sample and variant-level quality control procedures were applied before genotype imputation to the Trans-Omics for Precision Medicine (TOPMed) reference panel using Minimac4 on the Michigan Imputation Server. Detailed quality control procedures and filtering criteria are provided in the Supplementary Methods.

### Genetic risk of Alzheimer’s disease and association testing

To quantify the genetic risk of AD, we considered three genetic instruments: *APOE-Ԑ2* dosage, *APOE-Ԑ4* dosage, and a weighted AD genetic risk score (AD-GRS) derived from 83 variants at 75 established AD risk loci reported by Bellenguez et al.^19^ *APOE* alleles were directly genotyped, and the AD-GRS was calculated using published effect sizes from the PGS Catalog (PGS002280) implemented using PLINK v2.0.^20,21^

We tested associations between the three genetic instruments (*APOE-Ԑ2, APOE-Ԑ4,* and AD-GRS) and 120 regional ¹⁸F-FDG-PET measures defined by the AAL2 atlas using linear regression adjusted for age, sex, total intracranial volume, recruitment center, and the first four principal components (PCs) to account for population stratification related to genetic ancestry. We derived the significance threshold for multiple testing across the 120 correlated regional ¹⁸F-FDG-PET measures using a permutation-based min-P approach^22^ (10,000 permutations; P < 6.13 × 10^-4^**; Supplementary Fig. 1)**. Additional methodological details are provided in the Supplementary Methods.

### Genome-wide association study

GWAS were performed for the regional ¹⁸F-FDG-PET measures associated with AD genetic risk, in the 1,467 MEMENTO participants with both ¹⁸F-FDG-PET and genotype data that passed quality control. We used REGENIE,^23^ which fits a whole-genome ridge regression model to account for relatedness and polygenic effects (step 1) and then tests each variant by linear regression under an additive model (step 2). Inverse-normal transformed regional measures were adjusted for age, sex, total intracranial volume, recruitment center and the first four genetic principal components. We excluded variants with imputation R² < 0.5, minor allele frequency < 0.01 or effective allele count < 10. Genomic inflation was assessed with the genomic control factor (λ). We used P < 5 × 10⁻⁸ for genome-wide significance and P < 1 × 10⁻⁶ for suggestive association. Lead variants with suggestive or significant associations were followed up in an independent sample of 375 ADNI participants of European ancestry who had MCI at the time of ¹⁸F-FDG-PET acquisition.^24^ In ADNI, left angular gyrus metabolism was taken from [the globally normalized cerebral metabolic rate for glucose of the corresponding region among 70 regions of interest, processed by the ADNI PET Core]. It was analyzed with REGENIE under an additive model, adjusting for age, sex, total intracranial volume, and the first PCs. A follow-up association was considered significant at P < 0.025 (0.05/2 variants) with the same direction of effect as in MEMENTO. Finally, we meta-analyzed the genome-wide association statistics for the left angular gyrus from MEMENTO and ADNI using METAL.^25^ We used a sample size-weighted Z-score scheme because the regional measures differed in definition and scale between cohorts. Variants with heterogeneity P < 1 × 10⁻⁶ were excluded. Additional analytical details are provided in the Supplementary Methods.

### Functional annotation of the *TMEM132D* locus

We defined proxies of rs73155236 as variants in linkage disequilibrium (LD) with r² ≥ 0.8 within ±1 Mb, estimated in 503 individuals of European ancestry from the 1000 Genomes Project phase 3 using PLINK v1.9.^21,26^ We examined the association of rs73155236 and its proxies with gene expression, splicing, DNA methylation and protein abundance in brain tissue and brain cell types (single-nucleus expression quantitative trait loci [eQTLs] in seven cell types of the dorsolateral prefrontal cortex^27^ and in eight brain cell types,^28^ MetaBrain,^29^ PsychENCODE,^30^ BrainMeta and Brain-mMeta,^31,32^ brainSCOPE^33^ and FunGen-xQTL^34^), in arterial tissue and fibroblasts (GTEx v8.^35^ accessed through the eQTL Catalogue^36^), and in circulating immune cells (TenK10K expression, chromatin-accessibility and tandem-repeat QTLs in up to 28 cell types^37–39^). For *TMEM132D*, we applied a Bonferroni threshold across the 21 *TMEM132D* expression and splicing measurements available in brain datasets (P < 0.05/21 = 2.4 × 10^-3^) and, for all other genes, splicing events and CpG sites, across the 253 features tested (P < 2.0 × 10^-4^). We also estimated LD between rs73155236 and the lead variants of *TMEM132D* QTLs.

We characterized *TMEM132D* expression across brain, vascular and immune cell types using two single-cell atlases of the adult human brain and its vasculature.^40,41^ We positioned the variants relative to cell type-specific active enhancers and promoters (H3K27ac), open chromatin (ATAC-seq) and promoter-anchored chromatin interactions (PLAC-seq) in neurons, oligodendrocyte-lineage cells, microglia and astrocytes sorted from human cortex,^42^ and relative to candidate cis-regulatory elements (cCREs) identified by single-nucleus ATAC-seq across adult human brain cell subclasses (CATlas).^43^ We scored transcription-factor binding motifs on both alleles of each variant against the 1,019 JASPAR 2026 CORE vertebrate profiles^44^ using Biopython^45^ (motif match P < 10^-4^), scoring variants located within one motif length of each other jointly as haplotypes, and predicted splicing effects with SpliceAI.^46^ Finally, we used the sequence-based deep-learning model AlphaGenome-2^47,48^ in 35 brain tissues and cell types, to predict the effects of each variant, of rs73155236 and rs73155237 together, and of the complete nine-allele haplotype on chromatin accessibility and *TMEM132D* expression. We also computed the contribution of the locus to predicted *TMEM132D* expression (input-gradient enhancer-gene scoring), and three-dimensional contacts with the *TMEM132D* promoter. Details are provided in the Supplementary Methods.

## RESULTS

The demographic characteristics of MEMENTO study participants who underwent ¹⁸F-FDG-PET neuroimaging are summarized in **Table 1**. All participants were of European ancestry. At the time of brain imaging, none had clinical dementia; 836 participants had MCI, and 631 had a SCC. During the five-year follow-up, 112 participants developed AD. The demographic characteristics of the independent ADNI cohort comprising 375 participants with MCI and without clinical dementia at the time of brain imaging are also summarized in **Table 1**.

**Table 1.** Demographic characteristics of MEMENTO and ADNI study participants with ¹⁸F-FDG-PET neuroimaging.

| **Baseline variables** | **MEMENTO study (N=1,467)** | **ADNI study (N=375)** |
|---|---|---|
| Age (mean ± SD) | 70.72 ± 8.78 | 75.65 ± 6.54 |
| Male gender (n, %) | 596 (40.6) | 244 (65.1) |
| High education level** (n, %) | 835 (56.9) | 348 (92.8) |
| APOE2 (n, %) | 181 (12.3) | 35 (9.3) |
| APOE4 (n, %) | 428 (29.2) | 185 (49.3) |
| MCI (n, %) | 836 (57.0) | 375 |
| SCI (n, %) | 631(43.0) | 0 |
| <sup>18</sup>F-FDG-PET regional measure mean* | See **supplementary Fig. 2** for the distribution of regions of interest | See **supplementary Fig. 2** for the distribution of regions of interest |

\*Quantified across 120 brain regions of interest defined by the Anatomical Automatic Labeling (AAL2) atlas
\*\*Did complete primary education

### Association between genetic risk of AD and ¹⁸F-FDG-PET regional measures

We tested associations between AD genetic risk and 120 regional ¹⁸F-FDG-PET measures in MEMENTO cohort. After correcting for multiple testing (P < 6.13 × 10^-4^), we identified three regional measures significantly associated with AD genetic risk **(Table 2)**. APOE-Ԑ4 dosage was significantly associated with the left angular gyrus (β [SE] =-0.17 [0.05], P = 4.09 × 10^-4^) and right angular gyrus (β [SE] =-0.20 [0.05], P = 4.38 × 10^-5^), whereas the AD-GRS was significantly associated with the right hippocampus (β [SE] =-0.10 [0.03], P = 1.92 × 10^-4^) **(Table 2)**. We also observed nominal associations of the AD-GRS with the left and right angular gyri and of *APOE-Ԑ4* with the right hippocampus (P < 0.05). We did not identify any significant associations of ¹⁸F-FDG-PET measures with *APOE-Ԑ2*.

**Table 2:** List of regional¹⁸F-FDG-PET measures significantly associated with Alzheimer’s disease genetic risk score (AD-GRS) and APOE-ε4 dosages after Bonferroni correction for multiple comparisons (threshold: P < 6.13 × 10^-4^ [1.84 × 10⁻³/ 3]).

|  | **AD-GRS** |  | **APOE-Ɛ4** |  | **APOE-Ɛ2** |  |
| **Regional<sup>18</sup>F-FDG-PET measure** | **Beta (SE)** | **P** | **Beta (SE)** | **P** | **Beta (SE)** | **P** |
|---|---|---|---|---|---|---|
| Left Angular gyrus | -0.07 (0.03) | 0.01 | -0.17 (0.05) | 4.09 × 10<sup>–4</sup> | 0.02 (0.08) | 0.77 |
| Right Angular gyrus | -0.06 (0.03) | 0.03 | -0.20 (0.05) | 4.38 × 10<sup>–5</sup> | -0.05 (0.08) | 0.95 |
| Right Hippocampus | -0.10 (0.03) | 1.92E-4 | -0.14 (0.05) | 4.87 × 10<sup>–3</sup> | 0.02 (0.08) | 0.81 |

### GWAS on candidate regional ¹⁸F-FDG-PET measures

We performed GWAS on three regional ¹⁸F-FDG-PET measures associated with AD genetic risk: the right hippocampus and the left and right angular gyri. No genomic inflation was observed for any GWAS (λ = 1). The Manhattan and quantile-quantile (QQ) plots are shown in **Supplementary Figs. 3-5**. No variant reached the genome-wide significance (P < 5 × 10^-8^), likely reflecting the limited sample size of our discovery cohort. The GWAS on the left angular gyrus identified two loci showing suggestive associations (P < 1 × 10^-6^). These included an intronic variant in *TMEM132D* (rs73155236-G) on chromosome 12 (risk allele frequency [RAF] = 0.14, β [SE] =-0.24 [0.05], P = 4.68 × 10⁻⁷) and an intergenic variant near *MKLN1* (rs60465931-A) on chromosome 7 (RAF = 0.11, β [SE] =-0.25 [0.05], P = 4.27 × 10⁻⁷) (**Supplementary Fig. 3**). We followed both variants in 375 ADNI participants with MCI. Because the ADNI regional measure differs in definition and scale, we compared the direction of effect rather than its magnitude.^49,50^ rs73155236-G was associated with lower left angular gyrus metabolism in ADNI (β [SE] =-0.04 [0.02], P = 0.01), passing the Bonferroni threshold for the two variants tested (P < 0.025). However, the intergenic variant near the *MKLN1* locus (rs60465931) did not show evidence of association with the left angular gyrus regional measure (β [SE] =-0.03 [0.02], P = 0.16).

We performed a GWAS meta-analysis combining genetic association statistics of the left angular gyrus regional measure from the MEMENTO and ADNI cohorts using a sample size-weighted Z-score meta-analysis in the METAL. No genomic inflation was observed in the GWAS meta-analysis summary statistics (**Supplementary Fig. 6)**. This meta-analysis showed a strong association at *TMEM132D* with lead variant ‘rs73155236-G’ reaching borderline genome-wide significance (RAF=0.14, Z-score =-5.33, P = 9.57 × 10⁻⁸; **Fig. 2a** and **Table 3**) for the left angular gyrus regional measure. A regional association plot of variants at the *TMEM132D* locus is shown in **Fig. 2b**. The lead variant rs73155236 has not previously been associated with AD, Aβ-PET, Aβ-CSF, or pTau-CSF in published GWAS.^5,9,19^ (**Supplementary Table 1**).

**Figure 2.**
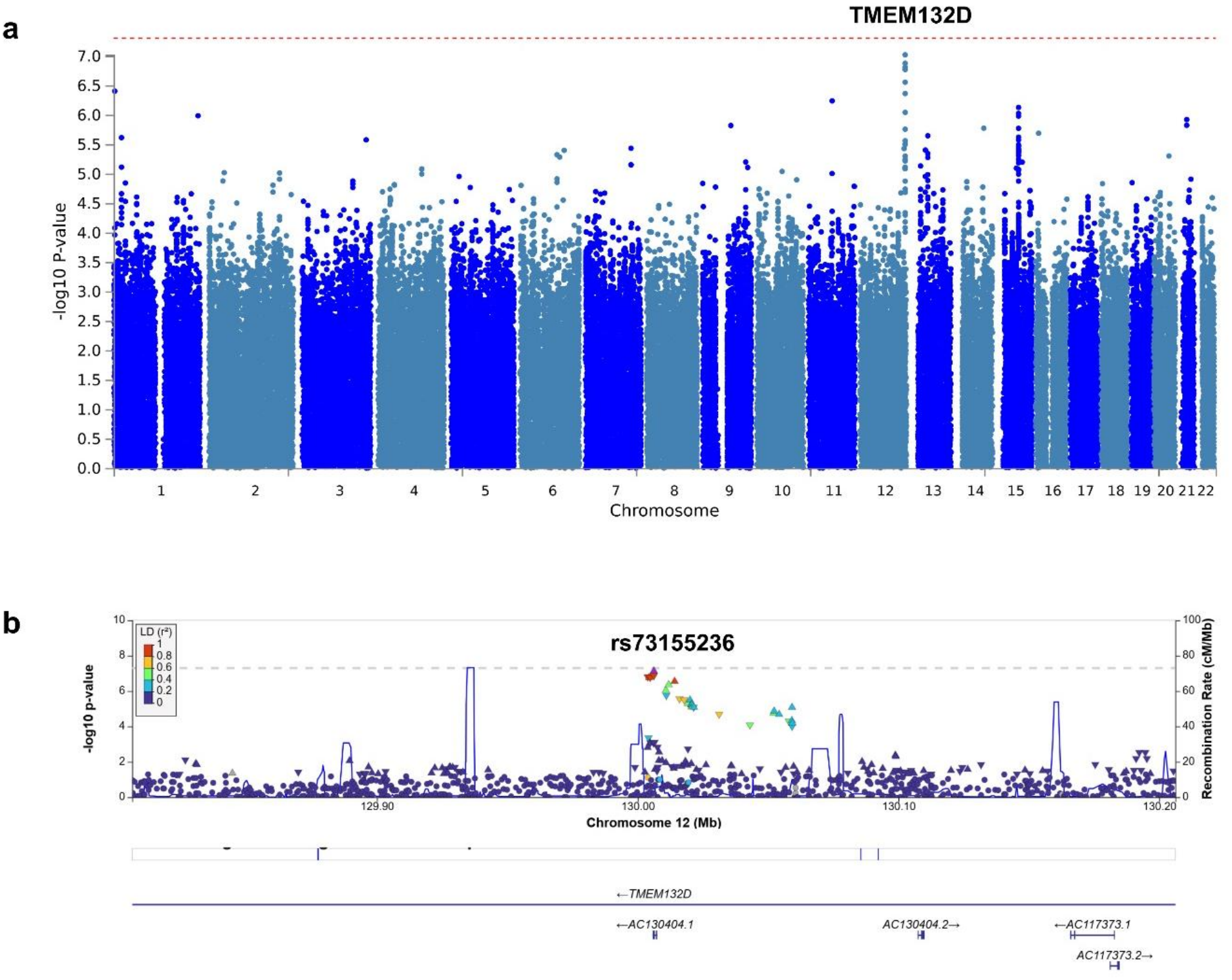
The Manhattan and regional association plots of GWAS meta-analysis on left angular gyrus regional ¹⁸F-FDG-PET measure in MEMENTO and ADNI cohorts. (**a**) The Manhattan plot illustrates genome-wide association signals for regional cerebral glucose metabolism in left angular gyrus, represented as –log₁₀(P) values plotted against chromosomal position. The most significant loci are annotated with their nearest gene. (**b**) Regional association plot of genetic variants at the *TMEM132D* locus with regional ¹⁸F-FDG-PET measure in left angular gyrus, highlighting the lead SNP rs73155236 and surrounding linkage disequilibrium structure.

**Table 3.** Genome-wide association meta-analysis summary statistics of left angular gyrus regional measure in MEMENTO and ADNI cohorts. The *TMEM132D* locus (lead SNP: rs73155236) showed a borderline association with left angular gyrus regional glucose metabolism in the meta-analysis.

|  |  |  |  |  | **Left Angular gyrus MEMENTO** |  | **Left Angular gyrus ADNI** |  | **Meta-analysis** |  |
| **SNP ID** | **GRCh37** | **Gene** | **RA\*/OA** | **RAF** | **β (SE)** | **P** | **β (SE)** | **P** | **Z** | **P** |
|---|---|---|---|---|---|---|---|---|---|---|
| rs73155236 | 12:130006171 | *TMEM132D* | G/A | 0.14 | -0.24 (0.05) | 4.60 × 10<sup>–7</sup> | -0.04 (0.02) | 0.01 | -5.33 | 9.57 × 10<sup>–8</sup> |
| rs60465931 | 7:130821514 | *MKLN1* | A/G | 0.11 | -0.25 (0.05) | 4.23 × 10<sup>–7</sup> | -0.02 (0.02) | 0.19 | -4.49 | 7.05 × 10<sup>–6</sup> |

**\***RA = risk allele; OA = other allele; RAF = risk allele frequency

### Molecular and regulatory follow-up of the *TMEM132D* association signal

Eight variants were in strong LD with rs73155236 (r^2^ ≥ 0.8 in Europeans; **Supplementary Table 2**). Together with rs73155236, they span 10.3 kb of intron 3 of *TMEM132D*, within a 58-kb haplotype block (r^2^ ≥ 0.2), approximately 380 kb downstream from the *TMEM132D* promoter (**Fig. 3**). Neither rs73155236 nor any of its proxies was associated with *TMEM132D* expression or splicing after correction for multiple testing in any brain dataset (21 measurements; smallest P = 8 × 10^-3^, in inhibitory neurons; **Supplementary Fig. 7** and **Supplementary Table 3**), nor with any of 253 other gene expression, splicing or DNA methylation features in brain and vascular tissues (smallest P = 3.3 × 10^-4^; **Supplementary Table 4**). *TMEM132D* expression was nonetheless under strong genetic control in neurons and astrocytes (for example, lead eQTL P = 1.8 × 10^-33^ in excitatory neurons), but none of the lead *TMEM132D* QTL variants was in LD with rs73155236 (all r^2^ ≤ 0.06; **Fig. 3** and **Supplementary Fig. 8**). In circulating immune cells, rs73155236 and its proxies did not lie in open chromatin and were not associated with chromatin accessibility or *TMEM132D* expression (**Supplementary Table 4**). In single-cell atlases of the human brain, *TMEM132D* was expressed predominantly in oligodendrocyte precursor cells (OPCs) and neurons (**Supplementary Fig. 9**).

**Figure 3.**
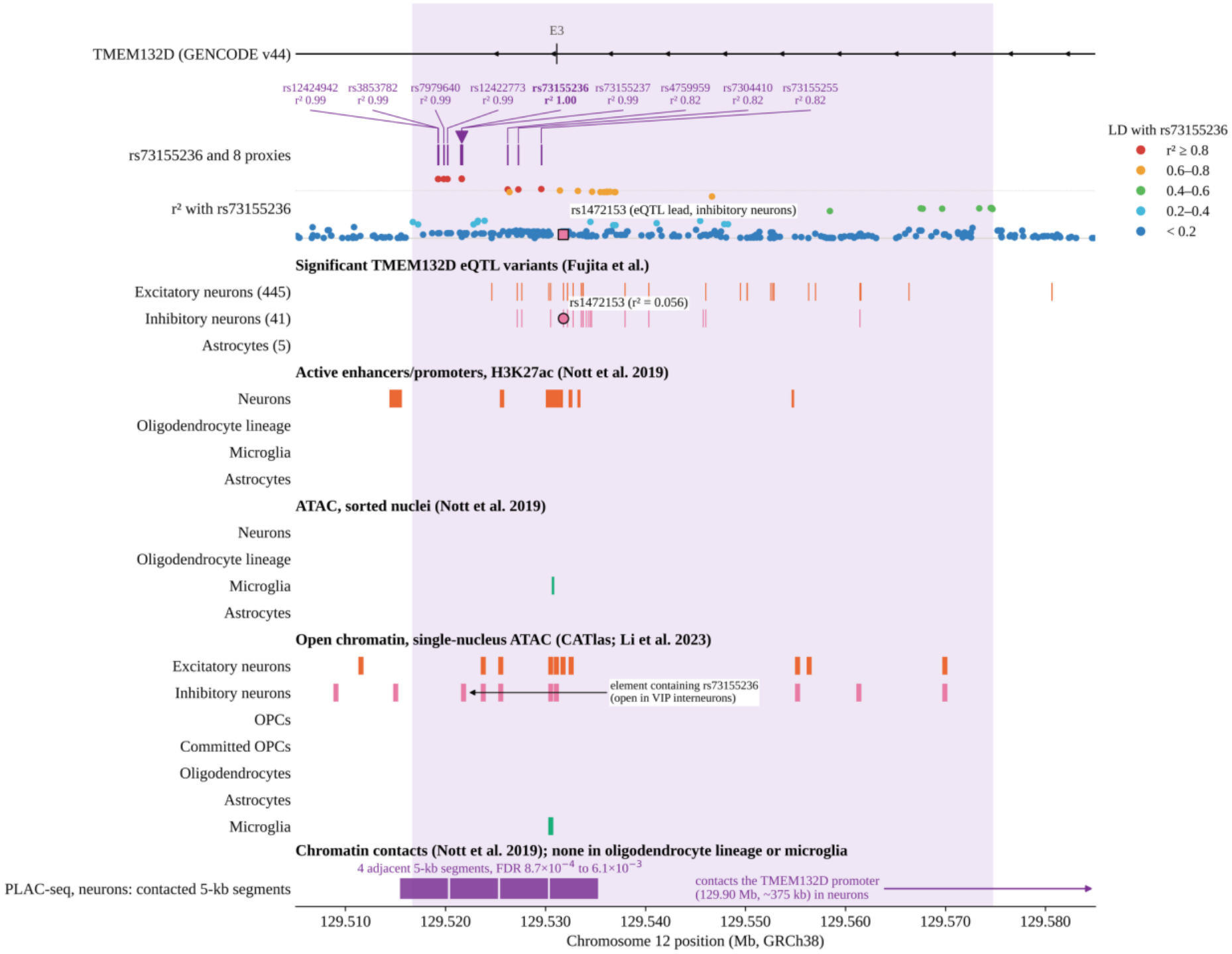
Functional annotation of the *TMEM132D* association block (chr12:129.505-129.585 Mb, GRCh38). Tracks, from top: TMEM132D gene model (minus strand; exon 3 indicated); rs73155236 and its eight proxies (r^2^ ≥ 0.8) with their r^2^; LD (r^2^) of all variants in the window with rs73155236 (1000 Genomes Europeans); significant *TMEM132D* eQTL variants in excitatory and inhibitory neurons and astrocytes^27^, with the inhibitory-neuron lead variant rs1472153 (r^2^ = 0.056 with rs73155236); H3K27ac peaks (active enhancers and promoters) and ATAC-seq peaks in neurons, oligodendrocyte-lineage cells, microglia and astrocytes sorted from human cortex^42^; candidate cis-regulatory elements accessible in brain cell classes (single-nucleus ATAC-seq; CATlas), with the element containing rs73155236 and rs73155237 (accessible in VIP interneurons) indicated; and the four adjacent 5-kb segments that interact with the *TMEM132D* promoter, approximately 380 kb away, in neurons (PLAC-seq, Nott et al; FDR 8.7 × 10^-4^ to 6.1 × 10^-3^). The shaded area marks the 58-kb LD block (r^2^ ≥ 0.2 with rs73155236).

In brain cell type-specific chromatin maps, the associated haplotype lay in a region with neuron-specific regulatory activity. rs73155236 and rs73155237 (r^2^ = 0.99; 7 bp apart) were located within a single cCRE (cCRE_124125; chr12:129,521,554-129,522,053, GRCh38) accessible in vasoactive intestinal peptide (VIP)-expressing inhibitory interneurons (**Fig. 3** and **Supplementary Table 2**). All cCREs within the 58-kb block were accessible in neuronal subclasses (one also in microglia), and none in OPCs, oligodendrocytes or astrocytes (**Fig. 3**). Similarly, the block contained five H3K27ac peaks, marking active enhancers, in neurons and none in oligodendrocyte-lineage cells, microglia or astrocytes **(Fig. 3 and Supplementary Fig. 10**). In neurons, four adjacent 5-kb segments spanning all nine variants (chr12:129,515,455-129,535,455) interacted with the *TMEM132D* promoter (PLAC-seq; FDR = 8.7 × 10^-4^ to 6.1 × 10^-3^), whereas no promoter interaction was detected at the block in oligodendrocyte-lineage cells or microglia (**Fig. 3** and **Supplementary Fig. 10**). Within the VIP-interneuron cCRE, the rs73155236-G allele disrupted a binding motif for interferon regulatory factors (motif score for IRF1, 11.8 to 7.5; for IRF7, 9.8 to 2.3; thresholds for P < 10^-4^; **Supplementary Fig. 12** and **Supplementary Table 5a**), whereas rs73155237 did not alter any additional motif when scored jointly with rs73155236 on the haplotype (**Supplementary Fig. 11** and **Supplementary Table 5b**). Motif changes predicted for the other proxies are listed in **Supplementary Table 5a**. SpliceAI predicted no splicing effect for any variant (all Δ scores ≤ 0.01; **Supplementary Table 5c**).

Predictions from AlphaGenome-2 independently supported the promoter contact and the neuronal specificity of the region. After adjustment for genomic distance, the model predicted that the 2-kb segments containing the proxies are the strongest contact partners of the *TMEM132D* promoter within the surrounding 1 Mb (observed/expected ratio, 1.41-1.52; 99.8th percentile; **Fig. 4 and Supplementary Table 6**). This prediction was consistent between the angular gyrus and the two cortical regions whose measured Hi-C data were used to train the model, the dorsolateral prefrontal cortex and the posterior cingulate gyrus **(Fig. 4)**. The model also predicted *TMEM132D* enhancer activity in inhibitory interneurons at two cCREs flanking the proxies (up to seven-fold above the enhancer threshold), but not at the cCRE containing rs73155236 or at any of its proxies **(Supplementary Figs. 13-14 and Supplementary Table 6)**. Both predicted enhancers coincided with neuronal H3K27ac peaks, and one lies adjacent to the neuronal segment that contacts the *TMEM132D* promoter **(Fig. 3 and Supplementary Fig. 14)**. Predicted enhancer activity was present in all five interneuron subclasses, named after their marker genes (*VIP, LAMP5, SNCG, SST* and *PVALB*), weak (≤ 1.5-fold) in excitatory neurons and OPCs, and absent in oligodendrocytes, astrocytes and microglia **(Supplementary Table 6)**. Consistent with this, the model predicted negligible effects of rs73155236 alone, together with rs73155237, or as part of the complete nine-variant haplotype on chromatin accessibility (|Δ| ≤ 0.02 log₂ in single-nucleus ATAC-seq; ≤ 0.06 in bulk-tissue DNase-seq) and on *TMEM132D* expression (|Δ| ≤ 0.006) in any brain tissue or cell type **(Supplementary Fig. 15 and Supplementary Table 6)**.

**Figure 4.**
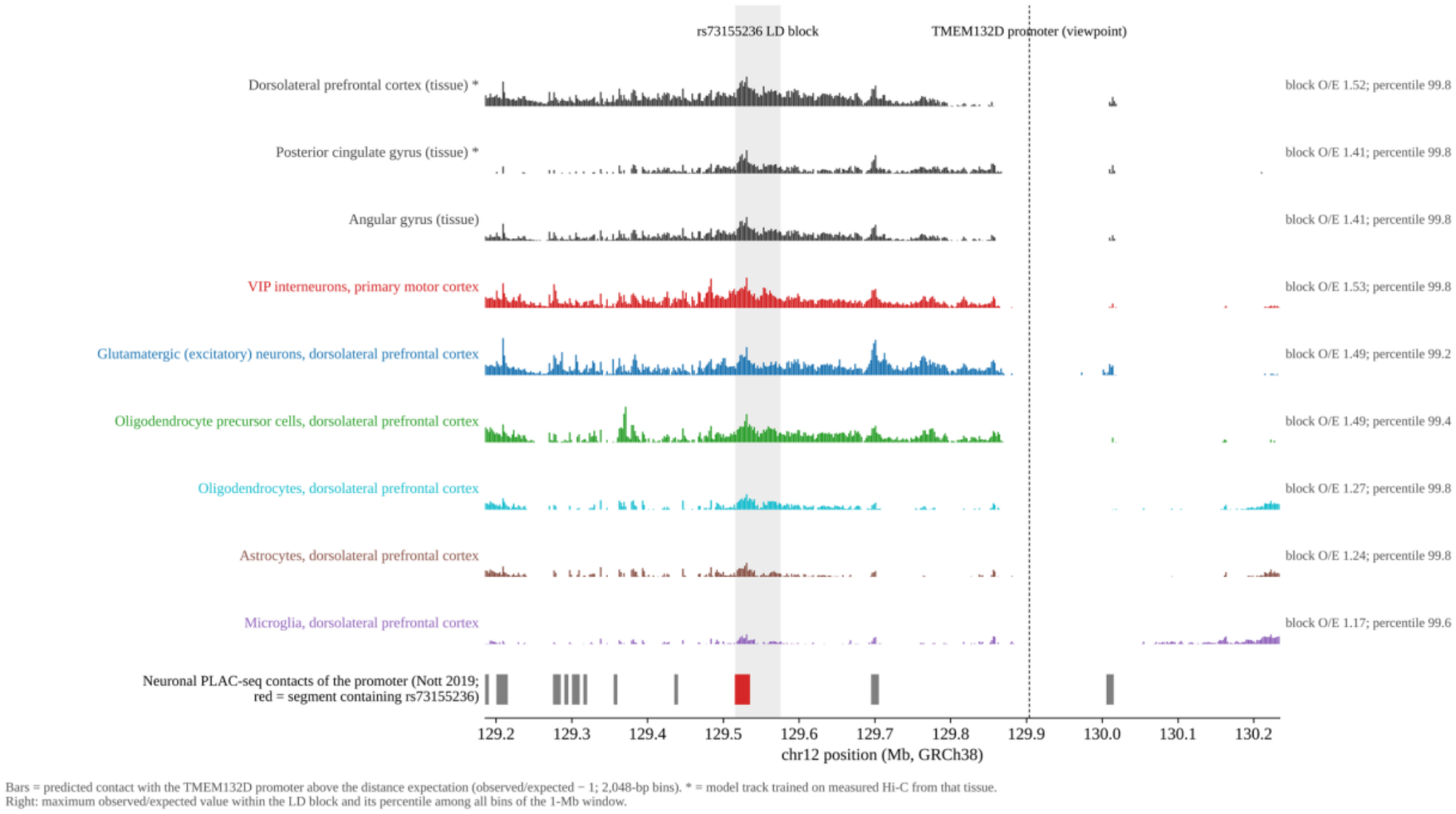
Predicted three-dimensional contacts of the *TMEM132D* promoter (AlphaGenome-2). For each 2,048-bp bin of the 1-Mb window, bars show the predicted contact frequency with the *TMEM132D* promoter (dashed line) relative to the mean contact frequency of all bin pairs at the same distance (observed/expected - 1), in brain tissues and cortical cell types. Asterisks mark tissues for which the model was trained on measured Hi-C data. The values on the right give the maximum observed/expected ratio within the 58-kb LD block (grey band) and its percentile among all bins of the window. The bottom track shows the promoter-anchored interactions measured in neurons by PLAC-seq^42^; red marks the segment containing rs73155236 and its proxies.

## DISCUSSION

In this proof-of-principle study of memory clinic outpatients without dementia, higher AD genetic risk was associated with lower glucose metabolism in the right hippocampus and bilateral angular gyri. The strongest signal, for the left angular gyrus, was at the *TMEM132D* locus, which nominally replicated in ADNI and gave a suggestive association in the meta-analysis of both cohorts. The associated variants lie in a block with neuron-restricted regulatory activity that contacts the *TMEM132D* promoter in cortical neurons, suggesting biological relevance. Together, this study supports the feasibility of genetic studies of regional ¹⁸F-FDG-PET measures and suggest that such studies may reveal genetic influences on cerebral glucose metabolism.

To our knowledge, this is the first hypothesis-free genetic investigation of 120 AAL2-derived regional ¹⁸F-FDG-PET measures in a memory clinic cohort comprising individuals with MCI or SCI but without dementia. Our findings provide genetic evidence linking AD susceptibility to metabolic vulnerability in the hippocampus and angular gyri. The hippocampus and angular gyri are key hubs of the default mode network (DMN). Our findings are consistent with previous neuroimaging and epidemiological studies implicating the DMN in AD pathogenesis.^51,52^ Previous neuroimaging studies have shown that Aβ deposition and cerebral hypometabolism preferentially occur within DMN regions, including the hippocampus and angular gyri, during the preclinical stages of AD.^52–54^ Our genetic findings provide complementary evidence that these metabolically vulnerable brain regions are also influenced by inherited susceptibility to AD.

Genetic studies of regional ¹⁸F-FDG-PET measures may identify molecular pathways contributing to cerebral hypometabolism that are distinct from those identified through amyloid- and tau-related biomarkers. Despite the small sample size, our GWAS on the left angular gyrus regional measure identified a borderline genome-wide significant association at the *TMEM132D* locus. Our functional annotation provides convergent support for *TMEM132D* as the target gene of the association with regional ¹⁸F-FDG-PET measures and points to neurons as a candidate cell type. First, the associated haplotype lies within *TMEM132D*, in a region whose regulatory activity is largely restricted to neurons. Active-enhancer marks in the haplotype block were present only in neurons, and rs73155236 lies within an element accessible in VIP interneurons. Second, this region contacts the *TMEM132D* promoter in human cortical neurons, physically linking the haplotype to the gene. Third, AlphaGenome-2, which predicts regulatory activity from DNA sequence alone, independently identified the same region as the strongest predicted contact partner of the *TMEM132D* promoter in the angular gyrus and as a *TMEM132D* enhancer in inhibitory interneurons. The agreement between experimental chromatin maps from the human brain and an independent sequence-based model strengthens the inference that this region regulates *TMEM132D* in neurons. A neuronal mechanism is consistent with what is known of *TMEM132D*. The gene is expressed mainly in neurons and OPCs, its C. elegans ortholog regulates neuronal morphogenesis.^55^ Because ¹⁸F-FDG uptake is closely coupled to neuronal and synaptic activity, genetic regulation of *TMEM132D* in neurons offers a plausible route to an effect on angular gyrus metabolism.

Independent proteomic studies also implicate TMEM132D in neurodegeneration. In a recent CSF proteomic study, TMEM132D abundance was associated with cognitive impairment independently of amyloid and tau biomarkers.^56^ This is relevant to our findings because ¹⁸F-FDG-PET hypometabolism is a marker of neurodegeneration in the AT(N) framework, and genetic determinants of regional metabolism may act through pathways parallel to, or downstream of, amyloid and tau. Integrative genomic and proteomic analyses have also prioritized TMEM132D as a candidate modulator of amyloid pathology,^57^ and TMEM132D contributes to a plasma proteomic model of AD, with a concordant association in CSF.^58^ Higher plasma abundance has been associated with a lower risk of clinical worsening in a recent preprint,^59^ and reduced CSF abundance has been reported in frontotemporal dementia.^60^ Whether rs73155236 influences TMEM132D protein levels remains to be tested. Neither rs73155236 nor its proxies were associated with *TMEM132D* expression or its protein abundance in current QTL resources. Notably, the cell type-resolved eQTL resources we examined pooled all inhibitory neurons into a single class,^27,28^ in which an effect confined to VIP interneurons, a minority of cortical inhibitory neurons,^61^ could be diluted. AlphaGenome-2 also did not predict a measurable allelic effect, which may reflect the modest effect sizes typical of common non-coding variants. Within the VIP-interneuron cCRE, the rs73155236-G allele was predicted to disrupt a binding site for the interferon regulatory factors IRF1 and IRF7, which could alter enhancer activity in an allele-specific manner. This hypothesis should be interpreted with caution. Under basal conditions, IRF1 and IRF7 are expressed at low levels in neurons,^61,62^ and public ChIP-seq resources report no binding of either factor at this element.^63,64^ However, these resources are derived largely from non-neuronal cells, so the absence of binding does not exclude it in neurons. Moreover, both factors are induced by interferon signaling,^65^ so an allelic effect might emerge mainly under inflammatory conditions, which are increasingly recognized in neurodegeneration.^66^

Despite its novelty, this proof-of-principle study has several limitations. First, the discovery analysis was limited by the small sample size of a single cohort, reducing statistical power to detect genome-wide significant loci. Second, the study included only individuals of European ancestry, limiting the generalizability of the findings to other populations. Third, imaging phenotypes differed between the MEMENTO and ADNI cohorts, with MEMENTO using AAL2-based regional measures and ADNI providing globally normalized cerebral metabolic rate for glucose measurements across 70 ROIs. This phenotypic heterogeneity may have reduced the power of the replication and meta-analysis. Fourth, the association at the TMEM132D locus reached only borderline genome-wide significance in the meta-analysis and therefore requires validation in larger independent cohorts. Future multi-cohort studies with harmonized imaging phenotypes will be important to validate these findings. Fifth, the functional annotation relied on the public resources and on sequence-based predictions, experimental validation for example, allele-specific reporter assays of the VIP-interneuron element will be required to identify the causal mechanism.

In conclusion, we present a proof-of-principle genetic investigation of regional ¹⁸F-FDG-PET measures in a memory clinic cohort without dementia. We identified associations between AD genetic risk and cerebral glucose metabolism in the hippocampus and angular gyri, together with a borderline genome-wide significant association between the *TMEM132D* locus and left angular gyrus metabolism. Functional annotation placed the associated haplotype in a neuronal regulatory region that contacts the *TMEM132D* promoter. These findings demonstrate the feasibility of genetic studies on regional ¹⁸F-FDG-PET measures and nominate *TMEM132D* as a candidate locus for further investigation. Future multi-cohort studies with harmonized imaging phenotypes will be important to validate these findings and further define the genetic architecture of cerebral glucose metabolism in AD.

## DATA AVAILABILITY

The GWAS Summary statistics generated in this study will be made available through the GWAS Catalog. The functional annotation used publicly available resources cited in the Methods and Supplementary Methods.

## ACKNOWLEDGEMENTS

We thank the MEMENTO and ADNI study participants, as well as the study team (especially the investigators and staff in the clinical centers and the coordination team), for their contributions and dedication to the study. We are grateful to the CATI (Centre d’Acquisition et de Traitement des Images) team for the centralized quality control and processing of the MEMENTO ¹⁸F-FDG-PET imaging data used in this study.

## Supplementary Methods

### ¹⁸F-FDG-PET Neuroimaging

The neuroimaging data underwent a series of preprocessing steps to ensure accuracy and consistency. First, motion correction was applied by realigning the frames of the images. Next, MRI T1-weighted images were coregistered to PET images to align the structural and functional data. Grey and white matter masks were then extracted from the MRI T1-weighted images using SPM8 software. Following preprocessing, PET data were corrected for partial volume effects caused by atrophy. This correction was performed using a two-compartmental partial volume correction method, which involved convolving a brain mask (derived from the sum of grey and white matter segmentations from the T1-weighted MRI) with the point-spread function specific to the PET scanner across all axes. This process estimated the proportion of brain tissue emitting radioactivity at each voxel, allowing for the adjustment of PET counts based on the estimated brain matter percentage.

Subsequently, the images were spatially normalized to a standard template in MNI space using SPM8. To account for individual variability, intensity normalization was performed by dividing each voxel’s value by the mean activity either across the entire cortex or within a reference region (such as the pons or vermis). Finally, voxel-based analysis methods in SPM8 were employed to compare different patient groups and to examine correlations between brain metabolism and clinical, biological, or other neuroimaging parameters. This comprehensive approach ensured robust and reliable analysis of the neuroimaging data.

### Genotyping, quality control, and imputation

DNA samples were genotyped using the Illumina Global Screening Array (GSA). Prior to imputation, stringent quality control measures were applied. SNPs with call rates < 95%, minor allele frequencies (MAF) less than 0.01%, or significant deviations from Hardy-Weinberg equilibrium (P < 1.00 × 10^-6^) were excluded. We also removed samples with call rate less than 0.05, heterozygosity beyond 3 standard deviation, failed sex-check using genotype data of X-chromosome, relates sample based on identity by descent (pi_hat>0.1875), principal component analysis outliers beyond 6 standard deviation of PC1 and PC2. These steps ensured the reliability and accuracy of the genetic data for downstream analyses. The genotype imputation was performed on the Michigan Imputation Server using the Minimac4 software considering all available reference haplotypes.

### AD genetic risk score

AD-GRS was calculated as the sum of an individual’s risk alleles weighted by their effect sizes using the formula below.

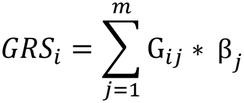

Where the GRS for individual (i) is the sum of the genotype dosage (G) of individual risk allele (j) multiplied by the its log transformed AD risk βj. The AD-GRS was calculated using the published scoring file (PGS002280) from the Polygenic Score Catalog. Risk allele dosages from the TOPMed-imputed genotype data were weighted by the corresponding effect estimates reported by Bellenguez et al. and summed using the --score function in PLINK v2.0. All 83 variants were available after quality control and included in the score calculation.

### Permutation-based multiple-testing correction

To account for correlations among the 120 regional ¹⁸F-FDG-PET measures, we empirically derived the significance threshold using a permutation-based min-P procedure. Participant identifiers were randomly shuffled while preserving the correlation structure among the imaging measures. For each permutation, the minimum P across all 120 association tests was recorded. After 10,000 permutations, the 95th percentile of the empirical distribution corresponded to P = 1.84 × 10⁻³. Because three independent genetic instruments were evaluated, the final significance threshold was P < 6.13 × 10⁻⁴ (1.84 × 10^-3^/3, Supplementary Fig. 1).

### Genome-wide association study

Variants with an imputation quality score (R²) < 0.50, minor allele frequency (MAF) < 0.01, or effect allele count (EAC < 10), or Hardy-Weinberg equilibrium (P-< 1.0 × 10⁻⁶) were excluded before GWAS. The EAC was calculated as the product of R², MAF, and sample size. The ADNI study employed globally normalized cerebral metabolic rate for glucose (CMRgl) measurements across 70 ROIs, with quality control and preprocessing conducted by the ADNI PET Core. The ADNI genetic data was genotyped on a combination of Human610-quad chips and Omni chips. Before imputation, variants with MAF<0.01, genotyping rate<0.98, Hardy-Weinberg Equilibrium P<1*10-6, and palindromics were excluded, as well as samples with call rate<0.98. Genotypes were imputed to the TOPMed reference panel on the University of Michigan server. After imputation, the Hardy-Weinberg Equilibrium filter was again applied and variants with R^2^<0.9 were excluded.

Prior to meta-analysis, variants with R^2^<0.5, MAF <0.01, and EAC <10 were excluded. Following the meta-analysis, we also excluded variants with a heterogeneity P less than 1 × 10⁻⁶.

### Functional annotation of the *TMEM132D* locus

#### Linkage disequilibrium and proxy variants

Linkage disequilibrium (LD) between rs73155236 and all variants within 1 Mb was estimated with PLINK v1.9^4^ in the 503 individuals of European ancestry of the 1000 Genomes Project phase 3,^1^ on GRCh38 coordinates. Variants with r² ≥ 0.8 were defined as proxies, and the region spanned by variants with r² ≥ 0.2 was defined as the haplotype block. Alleles were oriented to the haplotype carrying rs73155236-G (G haplotype), which was associated with lower left angular gyrus metabolism (Supplementary Table 2).

#### Quantitative trait loci

Summary statistics for rs73155236 and its proxies were retrieved for all molecular features reported in each resource: single-nucleus expression quantitative trait loci (eQTLs) in seven cell types of the dorsolateral prefrontal cortex (up to 397 donors)^10^ and in eight brain cell types (192 donors)^3^; bulk-tissue eQTLs in five brain regions (MetaBrain)^7^, the dorsolateral prefrontal cortex (PsychENCODE, 1,387 donors; Wang et al., 2018^26^) and the cortex (BrainMeta, 2,443 donors; Qi et al., 2022^21^); splicing QTLs in the cortex (BrainMeta; Qi et al., 2022^21^; DNA methylation QTLs in brain (Brain-mMeta; Qi et al., 2018^20^); single-cell QTLs from brainSCOPE^8^; splicing and protein QTLs from FunGen-xQTL^16^; and eQTLs in arterial tissue and fibroblasts from GTEx v8,^12^ accessed through the eQTL Catalogue.^15^ For *TMEM132D*, a Bonferroni threshold was applied across the 21 expression and splicing measurements available in brain (P < 0.05/21 = 2.4 × 10⁻³; Supplementary Table 3); for all other genes, splicing events and CpG sites, the threshold was set across the 253 features tested (P < 2.0 × 10⁻⁴; Supplementary Table 4). LD between rs73155236 and the lead variant of each *TMEM132D* QTL was estimated in the same reference panel. In circulating immune cells (TenK10K cohort), we examined single-cell chromatin accessibility peaks and chromatin-accessibility QTLs, including fine-mapped credible sets, in up to 28 cell types,^28^ eQTLs^6^ and tandem-repeat expression QTLs.^24^

#### Cell type-specific expression

*TMEM132D* expression across 27 brain, vascular and immune cell types was obtained from an integrated single-cell atlas of the adult human brain vasculature and parenchyma,^27^ using specificity, defined as the share of the gene’s total expression in each cell type, and the percentage of cells expressing the gene. A single-cell atlas of the human brain vasculature^25^ was used as a secondary resource. Expression of IRF1 and IRF7 in brain cell types was assessed in the single-nucleus data of the Human Protein Atlas^23^ and in a single-nucleus atlas of the adult human brain.^22^

#### Chromatin and chromatin interactions

The variants were positioned relative to H3K27ac peaks (active enhancers and promoters), ATAC-seq peaks and H3K4me3-anchored chromatin interactions (PLAC-seq, 5-kb resolution) of neurons (NeuN⁺), oligodendrocyte-lineage cells (OLIG2⁺), microglia (PU.1⁺) and astrocytes (LHX2⁺) isolated from human cortex by fluorescence-activated nuclei sorting^18^; PLAC-seq data were available for neurons, oligodendrocyte-lineage cells and microglia. Published coordinates (GRCh37) were converted to GRCh38 with UCSC liftOver. Candidate cis-regulatory elements (cCREs) and the brain cell subclasses in which they are accessible were obtained from a single-nucleus ATAC-seq atlas of the adult human brain (CATlas; Li et al., 2023^17^). Binding of IRF1 and IRF7 at the cCRE containing rs73155236 and at the *TMEM132D* promoter was assessed in public transcription-factor ChIP-seq resources (ReMap 2022, Hammal et al., 2022^13^; ENCODE transcription-factor ChIP-seq clusters, ENCODE Project Consortium^9^, 2020).

#### Transcription-factor binding motifs and splicing

The reference and alternative sequences around each variant were scored against the 1,019 JASPAR 2026 CORE vertebrate position frequency matrices,^19^ retrieved with pyJASPAR and converted to position-specific scoring matrices with Biopython,^5^ using a pseudocount of 0.8 and a background nucleotide composition of 41% GC. For each motif, the best-scoring match overlapping the variant on either strand was retained, and the score threshold corresponding to P < 10⁻⁴ was derived from the exact score distribution of the matrix. A motif was considered broken or created when the threshold was exceeded on one allele only; effects are reported for the allele on the G haplotype, and score differences are given in log₂ odds. Variants located within one motif length of each other (rs73155236 and rs73155237, 7 bp apart) were additionally scored jointly as haplotypes. Splicing effects were predicted with SpliceAI^14^ on GRCh38 with GENCODE annotation, within 50 bp and 500 bp of each variant; Δ scores ≥ 0.2 are generally considered informative. *Sequence-based prediction (AlphaGenome-2).* AlphaGenome-2^2^; Gayoso et al., 2026^11^) was queried through its application programming interface (alphagenome-2.0.0) with 1-Mb input sequences on GRCh38, in 35 brain conditions: cortical tissues (including the angular gyrus, inferior parietal lobule, dorsolateral prefrontal cortex and posterior cingulate gyrus) and cell types of the primary motor cortex, the dorsolateral prefrontal cortex and the whole brain. Variant effects were computed with the recommended scorers for rs73155236 alone, for rs73155236 and rs73155237 together (as a single 8-bp substitution), and for all nine alleles of the G haplotype together (10.3-kb substitution), as the difference between the G-haplotype and other alleles; chromatin accessibility was scored as the log₂ ratio in a 1,201-bp window (single-nucleus ATAC-seq) or 501-bp window (DNase-seq) centred on rs73155236, and expression as the log fold change over *TMEM132D* exons, using tracks trained on measured data only. The contribution of each region to predicted *TMEM132D* expression was estimated from input gradients; 500-bp tiles were scored with the enhancer-scoring module of the model and called active *TMEM132D* enhancers when the gradient score exceeded the recommended threshold (0.0012 for single-nucleus RNA-seq and 0.0017 for bulk RNA-seq conditions) and the tile was predicted to be accessible. Three-dimensional contacts were predicted as Hi-C contact maps at 2,048-bp resolution; for each bin, contact with the bin containing the *TMEM132D* transcription start site was divided by the mean contact of all bin pairs at the same genomic distance (observed/expected), and the maximum observed/expected value within the haplotype block was ranked among all bins of the window. Pre-computed AlphaGenome variant-impact scores for the nine variants were also retrieved. All AlphaGenome-2 results are predictions from DNA sequence.

## Supplementary Results

**Supplementary Figure 1.**
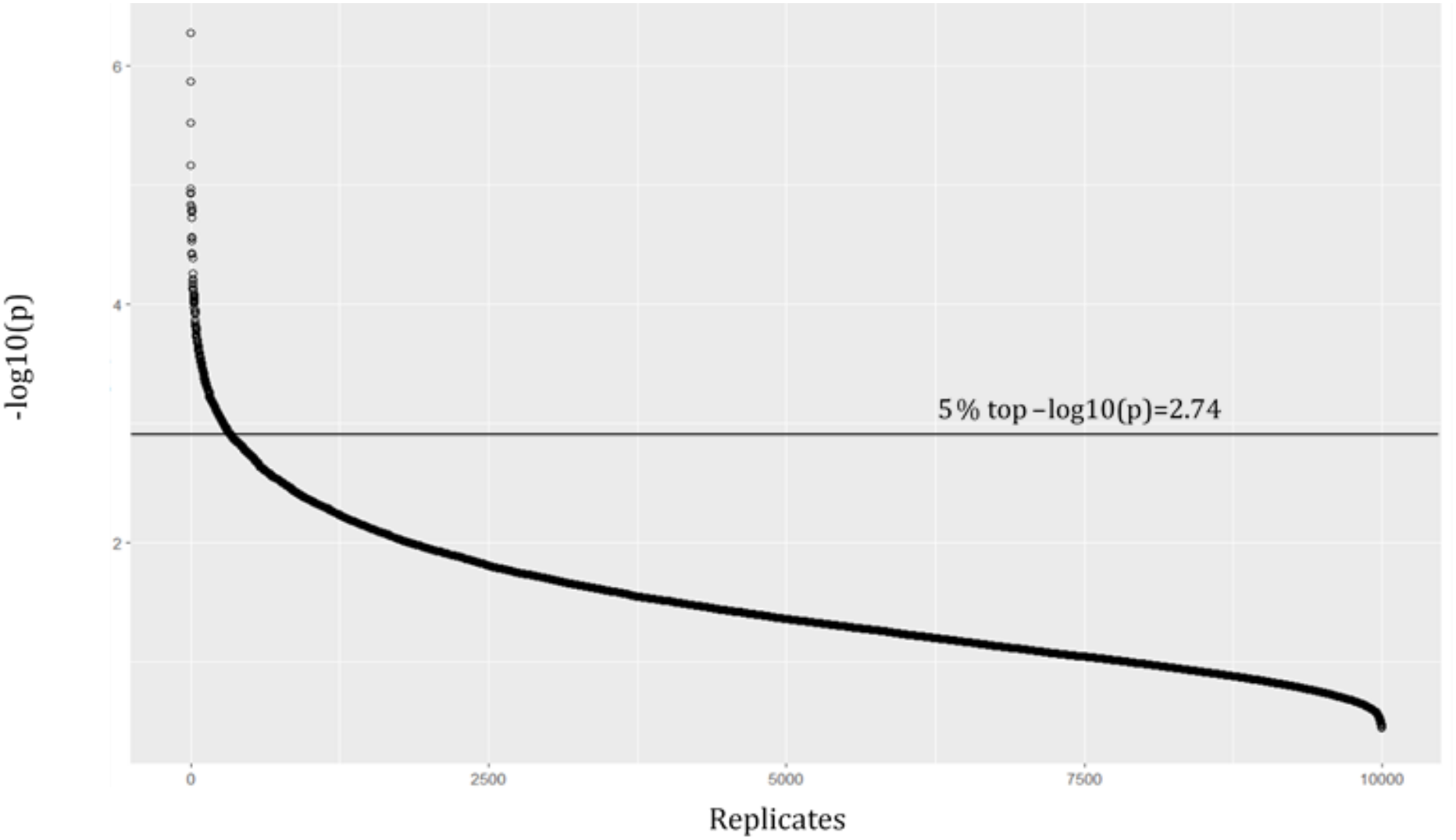
The permutation strategy to derive the significance threshold.

**Supplementary Figure 2.**
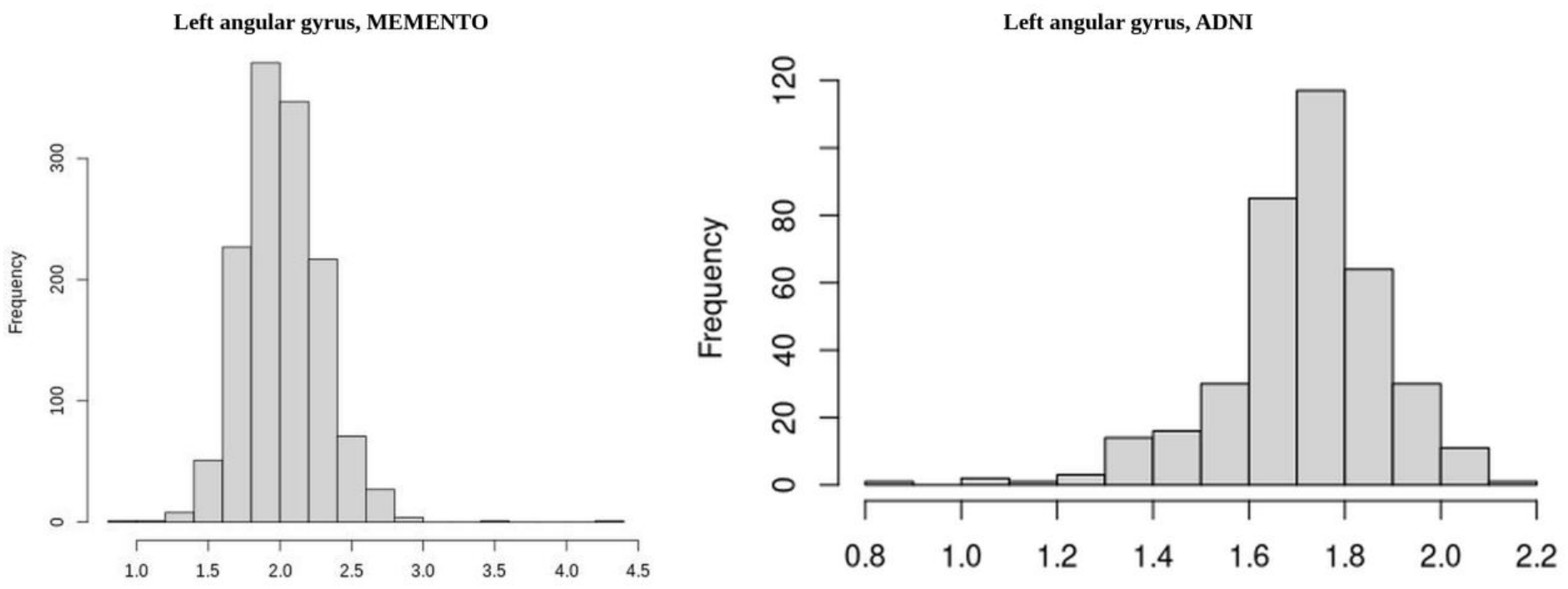
Distribution of the left angular gyrus regional measure in the MEMENTO and ADNI studies.

**Supplementary Figure 3.**
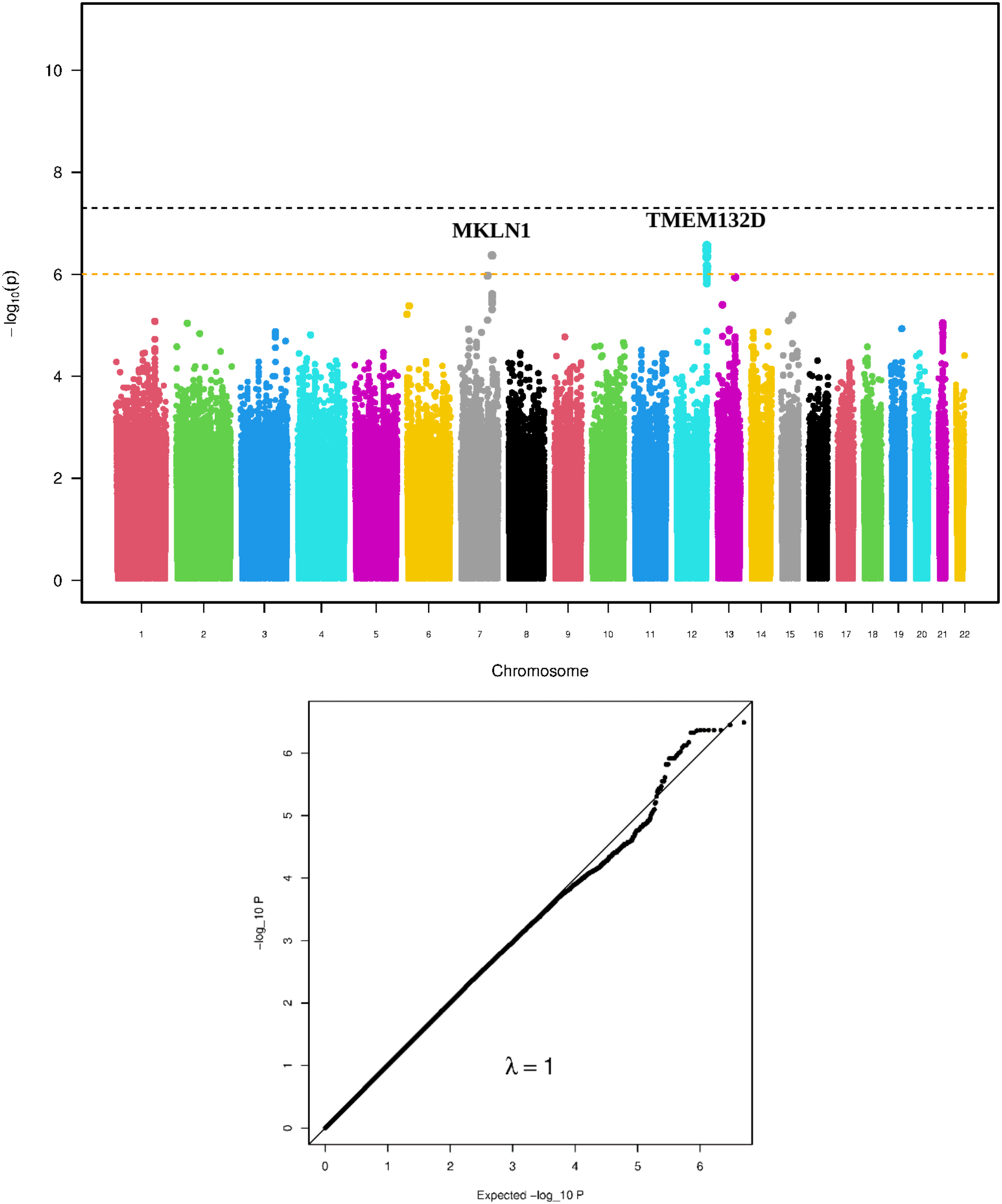
The Manhattan and QQ plots of GWAS on the left angular gyrus regional measure in MEMENTO. Manhattan plot displays genome-wide association signals (–log₁₀ P-values) across chromosomal positions, annotated with the nearest gene to the most significant variant. QQ plot compares observed versus expected P-value distributions, with the genomic inflation factor (λ) indicating minimal population stratification.

**Supplementary Figure 4.**
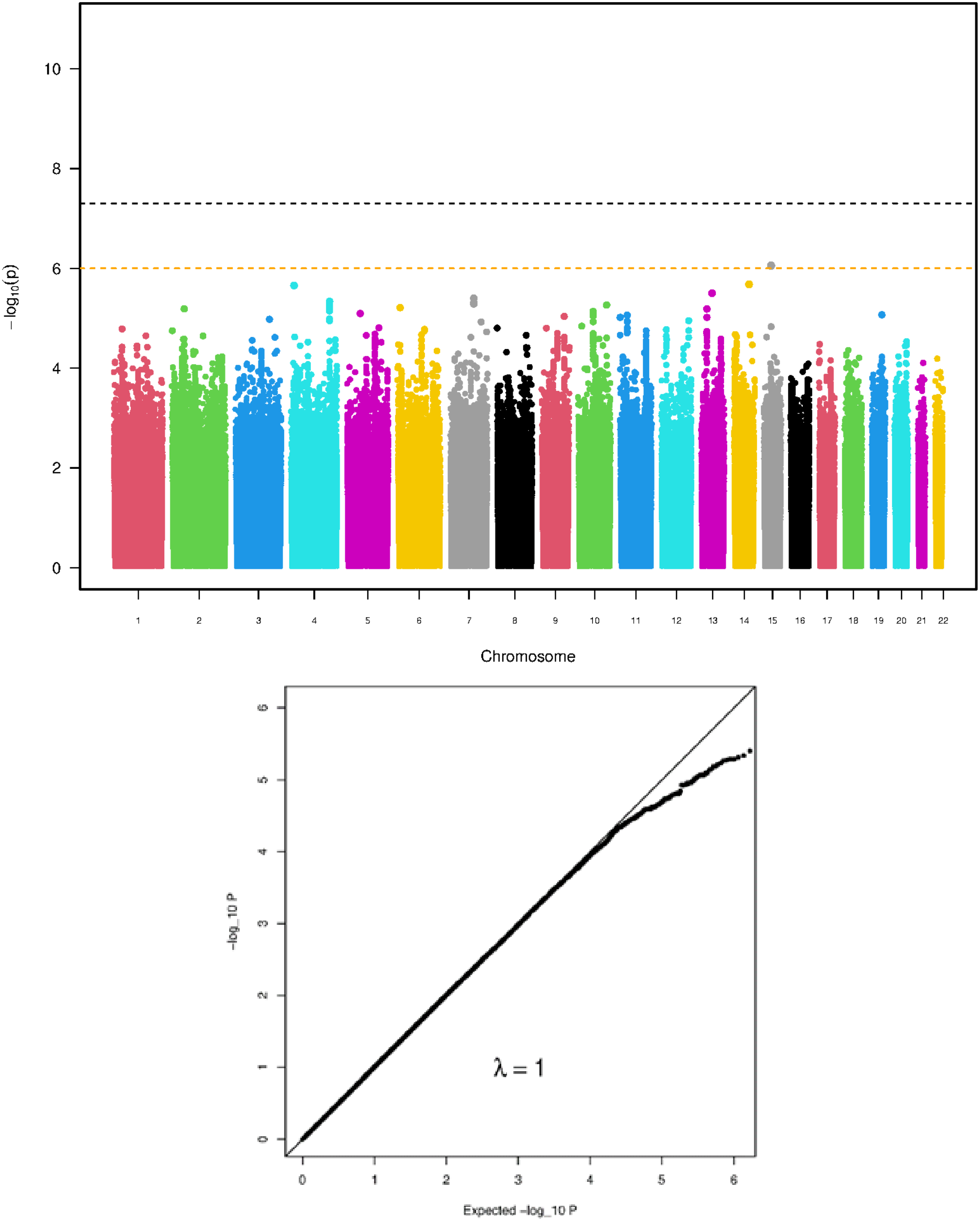
The Manhattan and QQ plots of GWAS on the right angular gyrus regional measure in MEMENTO. Manhattan plot displays genome-wide association signals (–log₁₀ P-values) across chromosomal positions, annotated with the nearest gene to the most significant variant. QQ plot compares observed versus expected P-value distributions, with the genomic inflation factor (λ) indicating minimal population stratification.

**Supplementary Figure 5.**
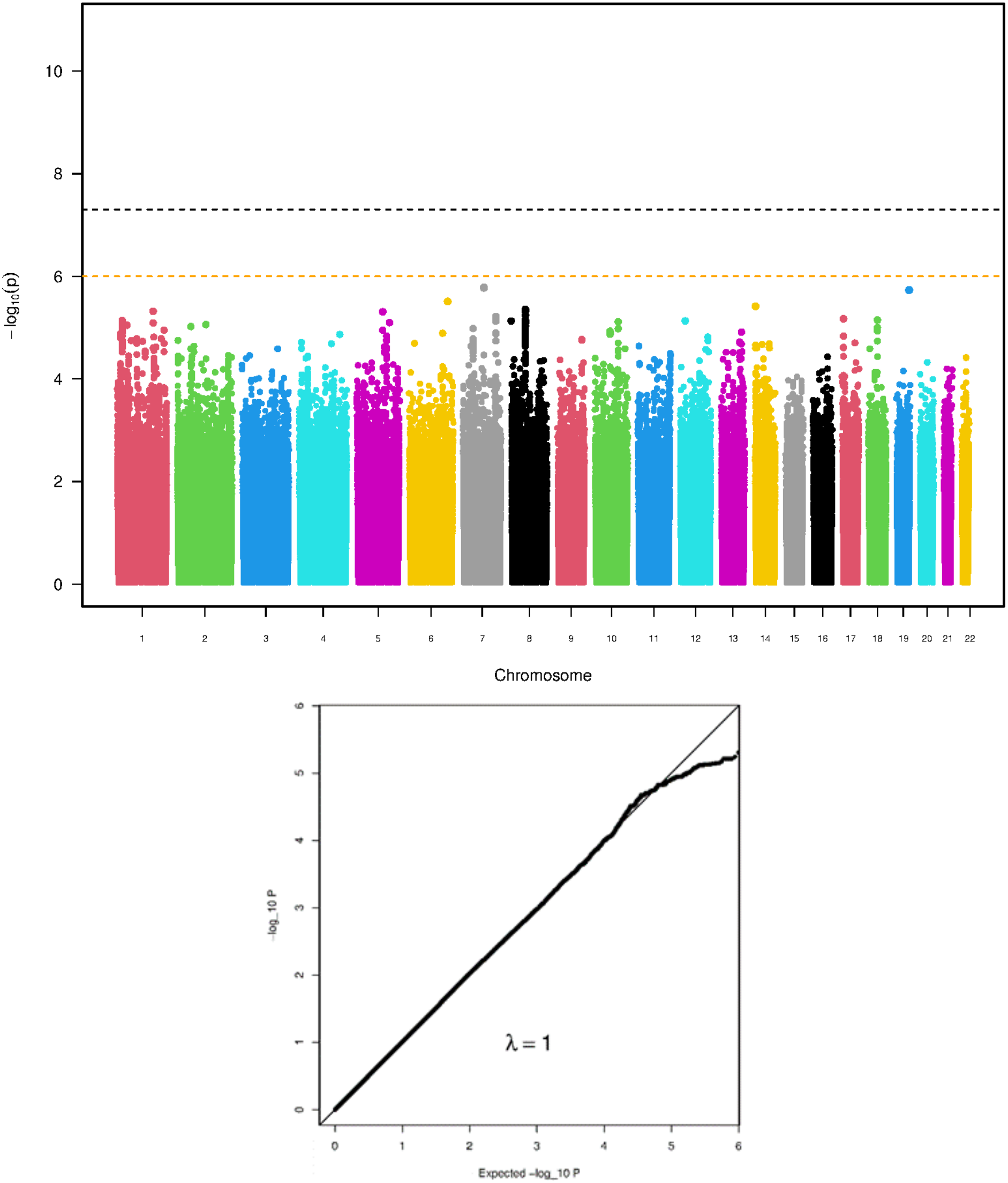
The Manhattan and QQ plots of GWAS on the right hippocampus regional measure in MEMENTO. Manhattan plot displays genome-wide association signals (–log₁₀ P-values) across chromosomal positions, annotated with the nearest gene to the most significant variant. QQ plot compares observed versus expected P-value distributions, with the genomic inflation factor (λ) indicating minimal population stratification.

**Supplementary Figure 6.**
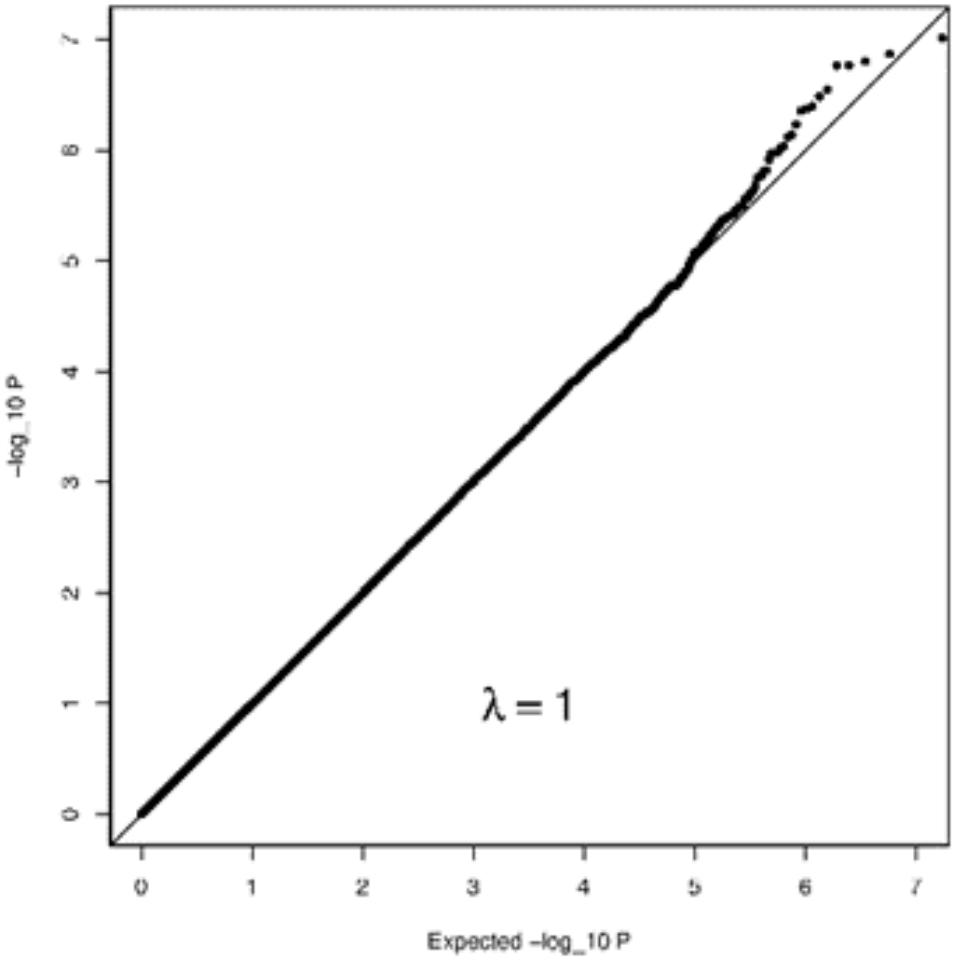
The QQ plot of the GWAS meta-analysis on the left angular gyrus regional measure in the MEMENTO and ADNI cohorts. QQ plot compares observed versus expected P-value distributions, with the genomic inflation factor (λ) indicating minimal population stratification.

**Supplementary Figure 7.**
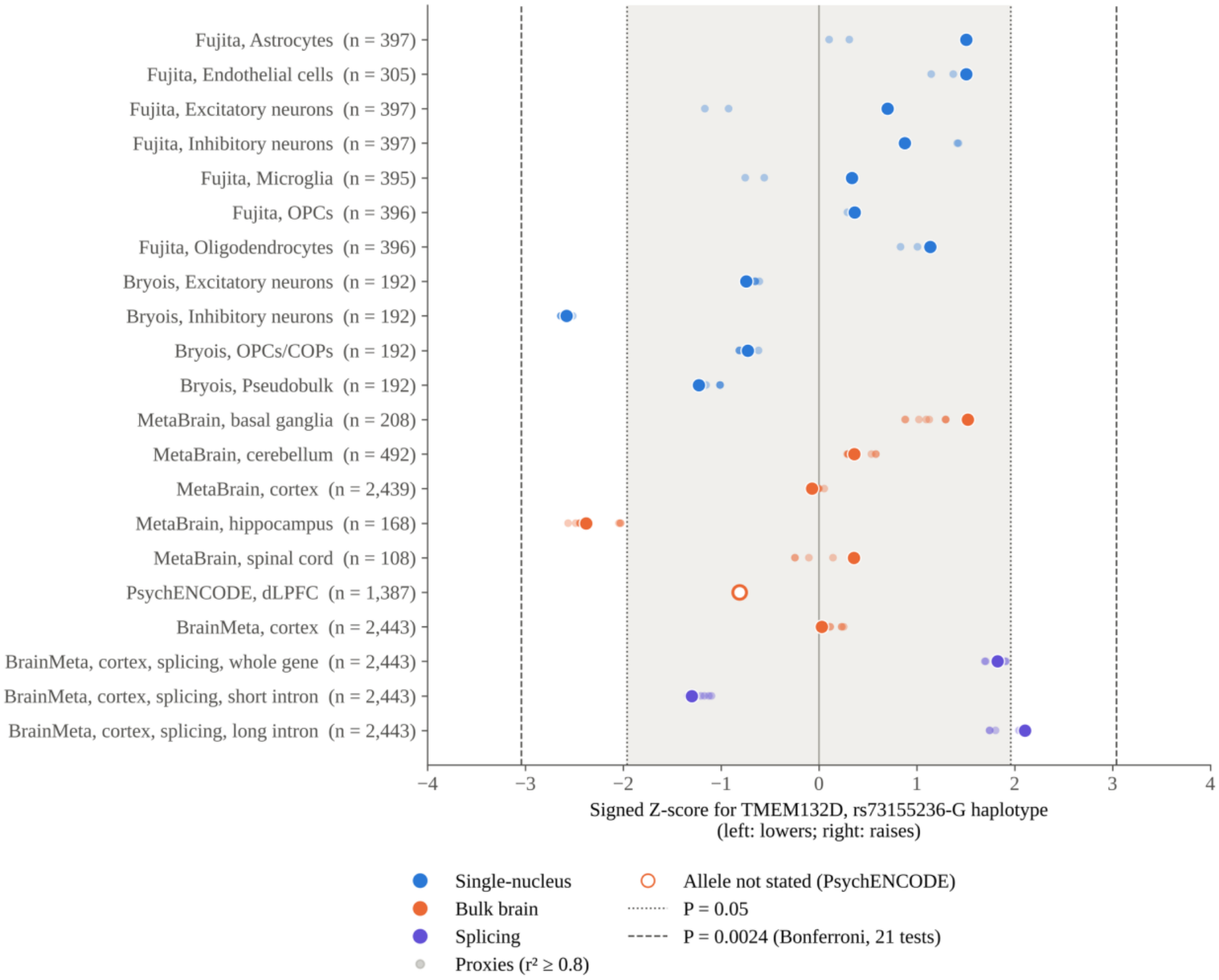
Association of rs73155236 and its proxies with *TMEM132D* expression and splicing in brain. Each row is one of the 21 *TMEM132D* expression or splicing measurements (dataset, cell type or region, and number of donors). Large symbols show the Z-score of rs73155236 and small symbols those of its eight proxies (r² ≥ 0.8), oriented to the rs73155236-G haplotype (negative values, lower *TMEM132D* expression; positive values, higher expression). Blue, single-nucleus eQTL datasets; orange, bulk-brain eQTL datasets; purple, splicing QTLs; open symbol, PsychENCODE, which does not report the tested allele. Dotted lines, P = 0.05; dashed lines, Bonferroni threshold for 21 measurements (P = 2.4 × 10⁻³). No measurement passed the Bonferroni threshold (Supplementary Table 3).

**Supplementary Figure 8.**
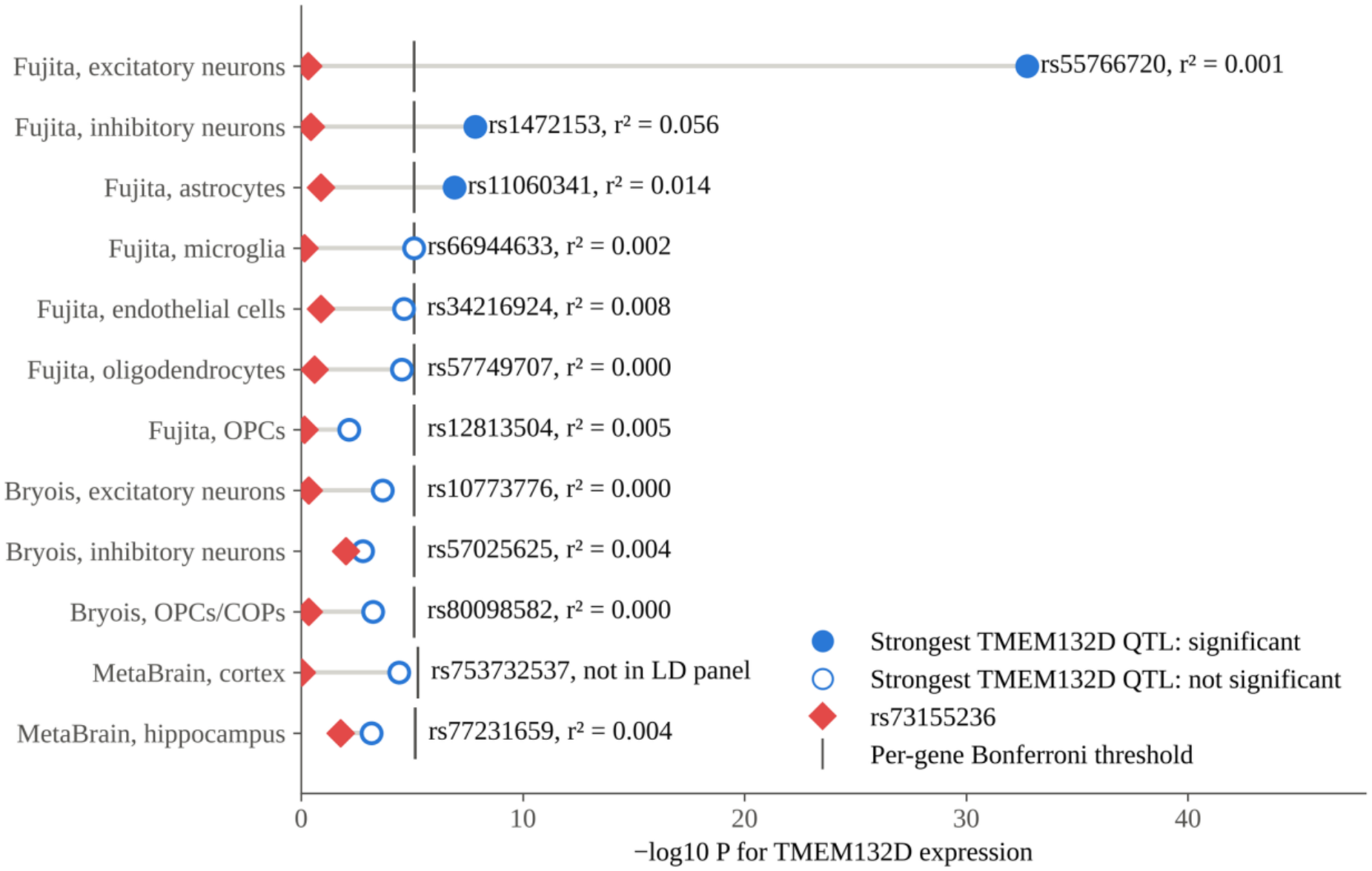
The lead variants of *TMEM132D* expression QTLs are not in linkage disequilibrium with rs73155236. For each brain eQTL dataset, the −log₁₀ P of the strongest *TMEM132D* eQTL variant (circle; filled, significant after Bonferroni correction for the variants tested for *TMEM132D*; open, not significant) and of rs73155236 (diamond). Vertical lines mark the per-gene Bonferroni threshold. Labels give the lead variant and its LD (r²) with rs73155236 (1000 Genomes Project, European ancestry); rs753732537 is not present in the LD reference panel. Strong *TMEM132D* eQTLs exist in neurons and astrocytes, but none of their lead variants is in LD with rs73155236 (Supplementary Table 4).

**Supplementary Figure 9.**
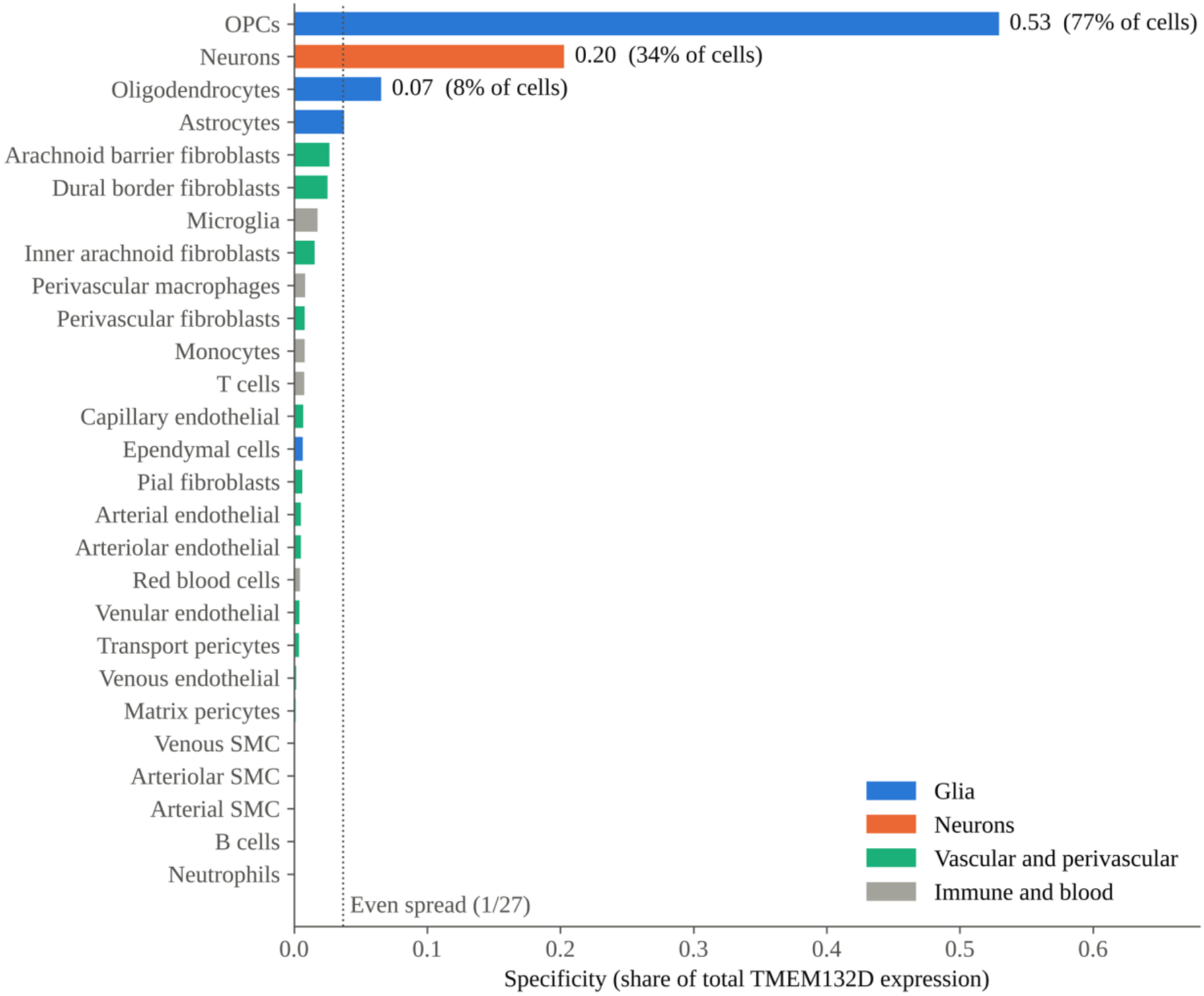
Expression of *TMEM132D* across human brain cell types. Specificity of *TMEM132D* expression (share of the gene’s total expression in each cell type) across 27 cell types of an integrated single-cell atlas of the adult human brain and its vasculature (Wang et al., 2026^27^), coloured by cell class. For the three cell types with the highest specificity, the percentage of cells expressing *TMEM132D* is also given. The dotted line marks an even distribution across cell types (1/27). OPCs, oligodendrocyte precursor cells; SMC, smooth muscle cells.

**Supplementary Figure 10.**
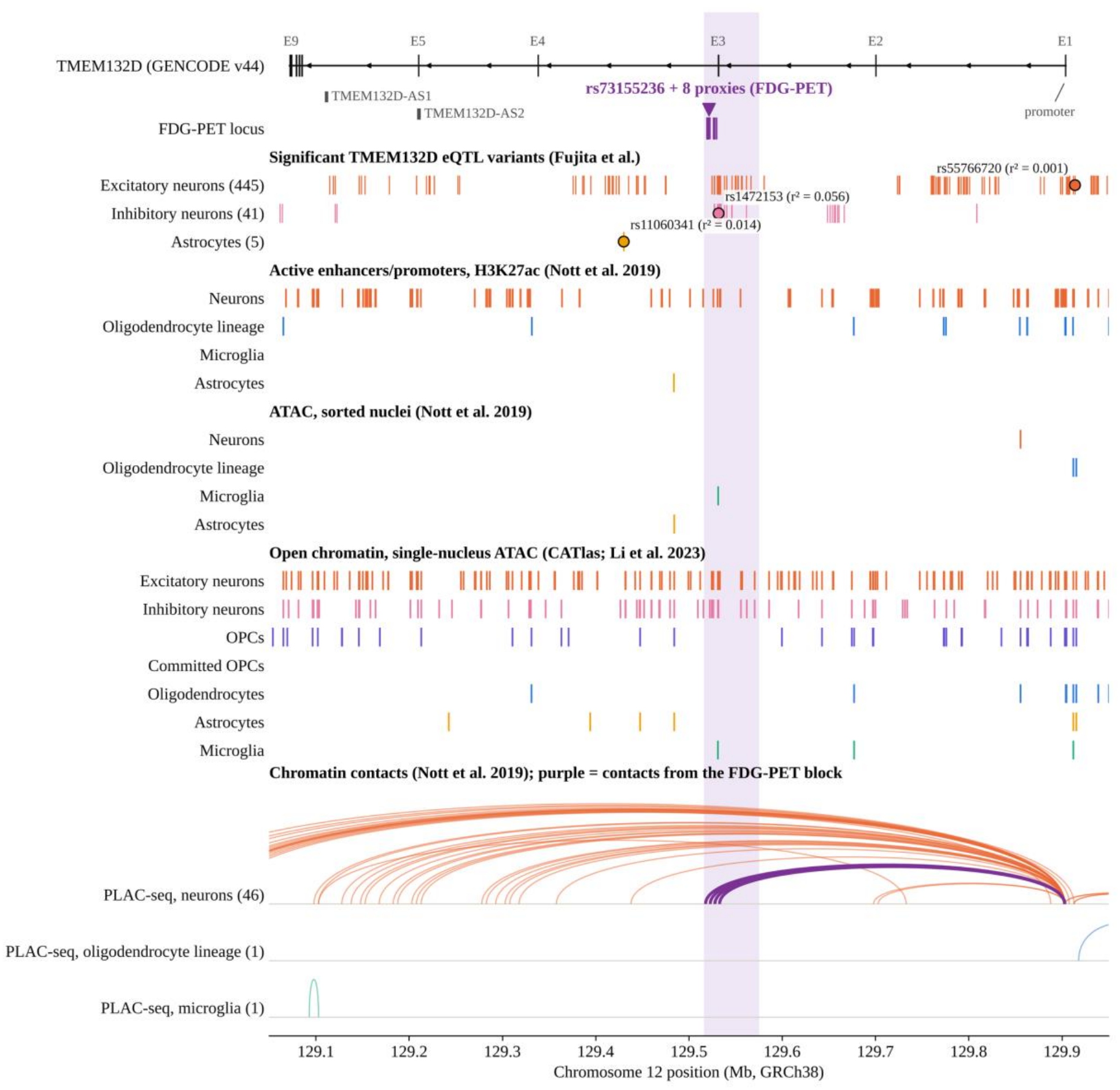
Regulatory landscape of *TMEM132D* in brain cell types. Tracks across the *TMEM132D* gene (chr12:129.05–129.95 Mb, GRCh38; minus strand; exons E1–E9, with the promoter at the right). From top: position of rs73155236 and its eight proxies; significant *TMEM132D* eQTL variants in excitatory and inhibitory neurons and astrocytes,^10^ with the lead variant of each cell type and its r² with rs73155236; H3K27ac peaks and ATAC-seq peaks in neurons, oligodendrocyte-lineage cells, microglia and astrocytes sorted from human cortex^18^; cCREs accessible in brain cell classes (single-nucleus ATAC-seq, CATlas; Li et al., 2023^17^); and promoter-anchored chromatin interactions (PLAC-seq) in neurons, oligodendrocyte-lineage cells and microglia (Nott et al., 2019^18^; number of interactions in the window in parentheses). Purple arcs, interactions between the segments containing rs73155236 and its proxies and the *TMEM132D* promoter, detected in neurons only. Shaded band, 58-kb LD block (r² ≥ 0.2 with rs73155236).

**Supplementary Figure 11.**
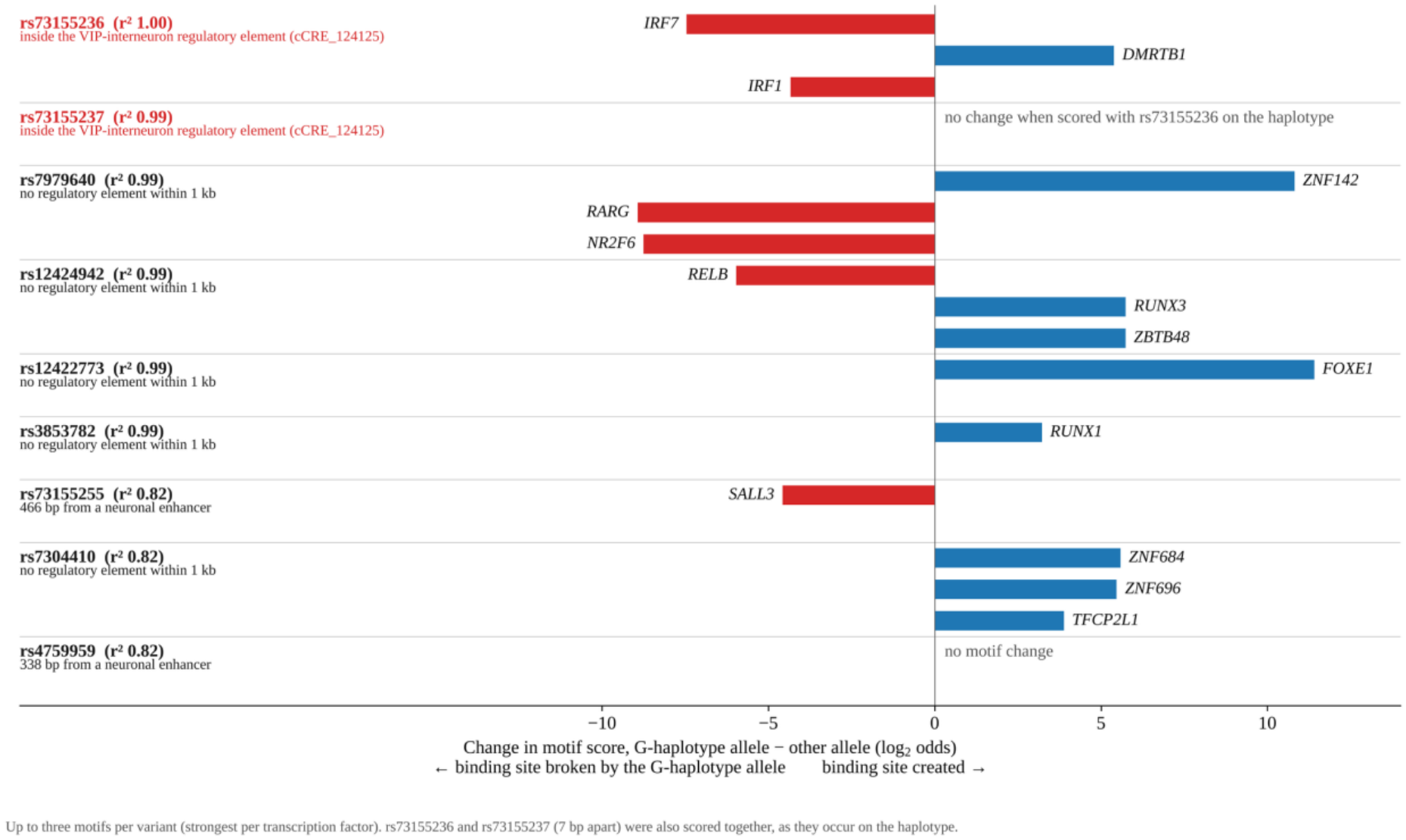
Transcription-factor binding motifs altered by rs73155236 and its proxies. For each variant (with its r² with rs73155236 and its regulatory context), bars show the change in motif score (log₂ odds) of the allele on the rs73155236-G haplotype relative to the other allele, for JASPAR 2026 CORE vertebrate motifs matched (P < 10⁻⁴) on one allele only. Red, binding site broken by the G-haplotype allele; blue, binding site created. Up to three motifs per variant are shown (the strongest per transcription factor); the complete results are given in Supplementary Table 5. rs73155236 and rs73155237, which lie 7 bp apart within the cCRE accessible in VIP interneurons (cCRE_124125), were also scored jointly, as they occur on the haplotype; scored jointly, rs73155237 did not alter any further motif. SpliceAI predicted no splicing effect for any variant (all Δ scores ≤ 0.01).

**Supplementary Figure 12.**
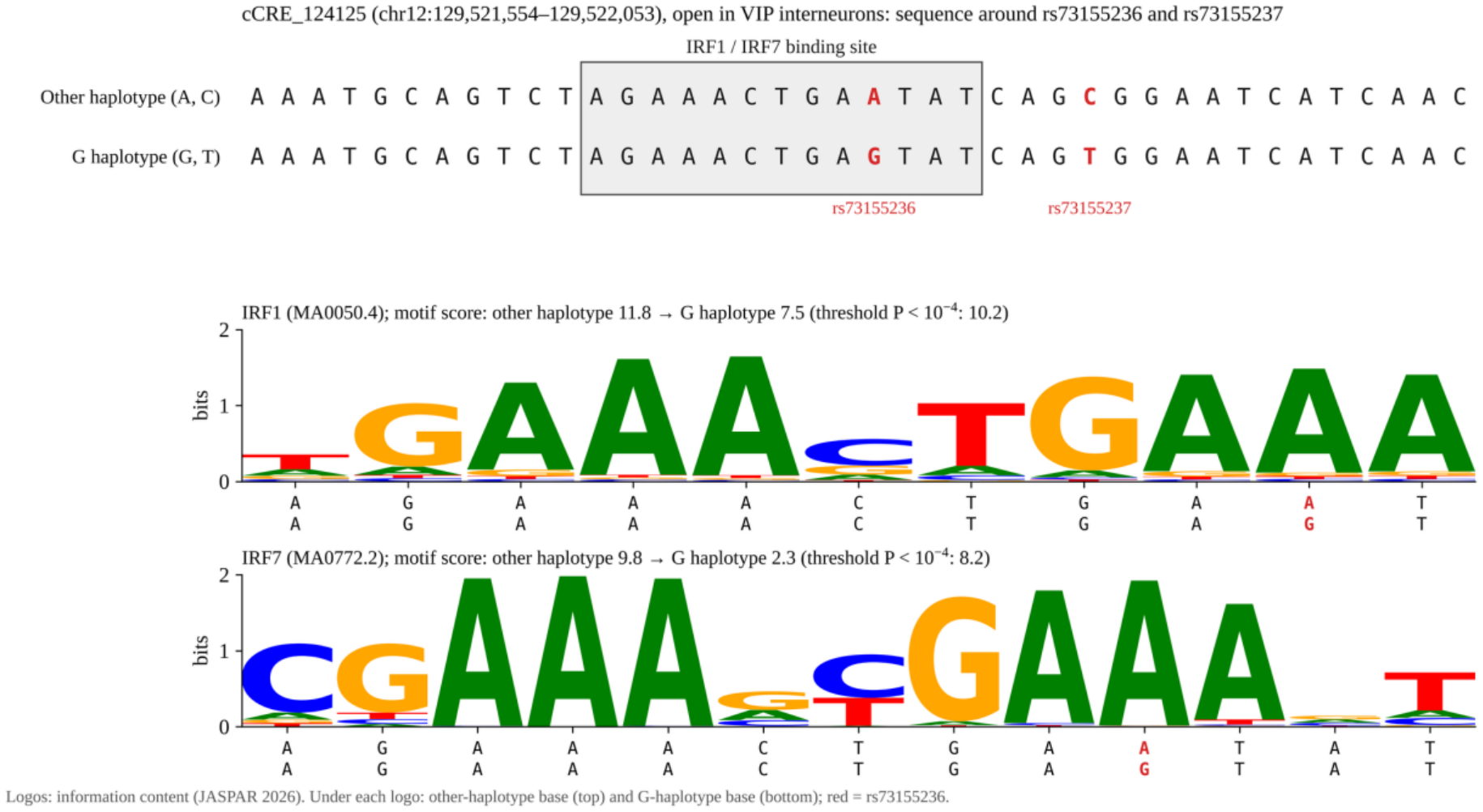
The rs73155236-G allele disrupts a predicted IRF1/IRF7 binding site in the VIP-interneuron cCRE. Top, sequence of the cCRE (chr12:129,521,554–129,522,053, GRCh38) around rs73155236 and rs73155237 on the two haplotypes; the box marks the predicted IRF1/IRF7 binding site. Bottom, JASPAR 2026 sequence logos of IRF1 (MA0050.4) and IRF7 (MA0772.2) aligned with the site; under each logo, the base of the other haplotype (top) and of the G haplotype (bottom); red, rs73155236. The motif scores on the two haplotypes and the threshold for P < 10⁻⁴ are given above each logo. This is a sequence-based prediction; no IRF binding has been reported at this site in public ChIP-seq resources.

**Supplementary Figure 13.**
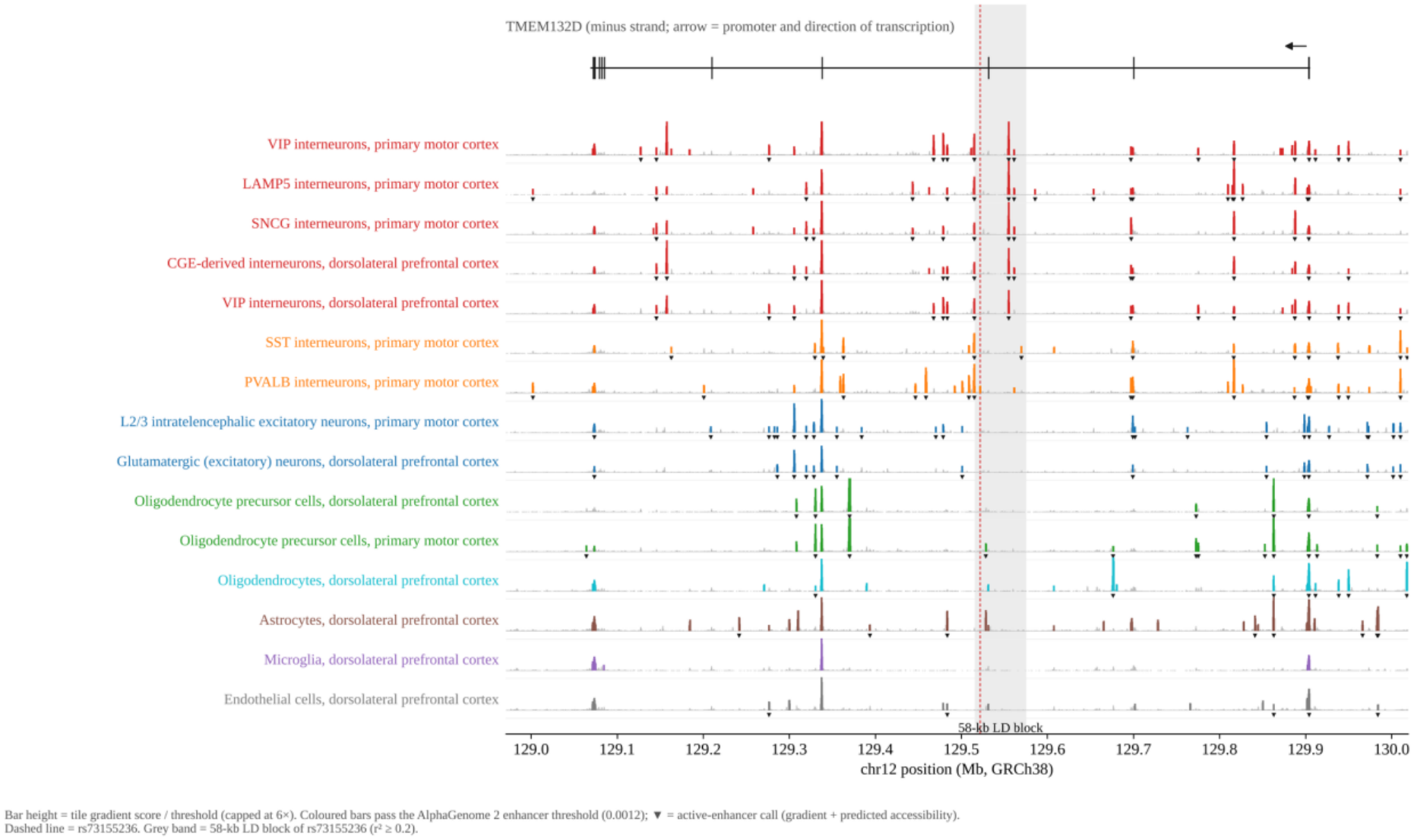
AlphaGenome-2 enhancer-to-gene map of *TMEM132D* in brain cell types. Each row shows, for one brain cell type, the contribution of each 500-bp tile to predicted *TMEM132D* expression (input-gradient score relative to the AlphaGenome-2 enhancer threshold, capped at six-fold) across the 1-Mb window around *TMEM132D* (gene model at top; arrow, promoter and direction of transcription). Coloured bars pass the enhancer threshold; triangles mark active-enhancer calls (gradient score above the threshold and predicted accessibility). Dashed line, rs73155236; grey band, 58-kb LD block. Colours denote cell classes: red, caudal ganglionic eminence-derived interneurons (VIP, LAMP5 and SNCG); orange, medial ganglionic eminence-derived interneurons (SST and PVALB); blue, excitatory neurons; green, OPCs; cyan, oligodendrocytes; brown, astrocytes; purple, microglia; grey, endothelial cells.

**Supplementary Figure 14.**
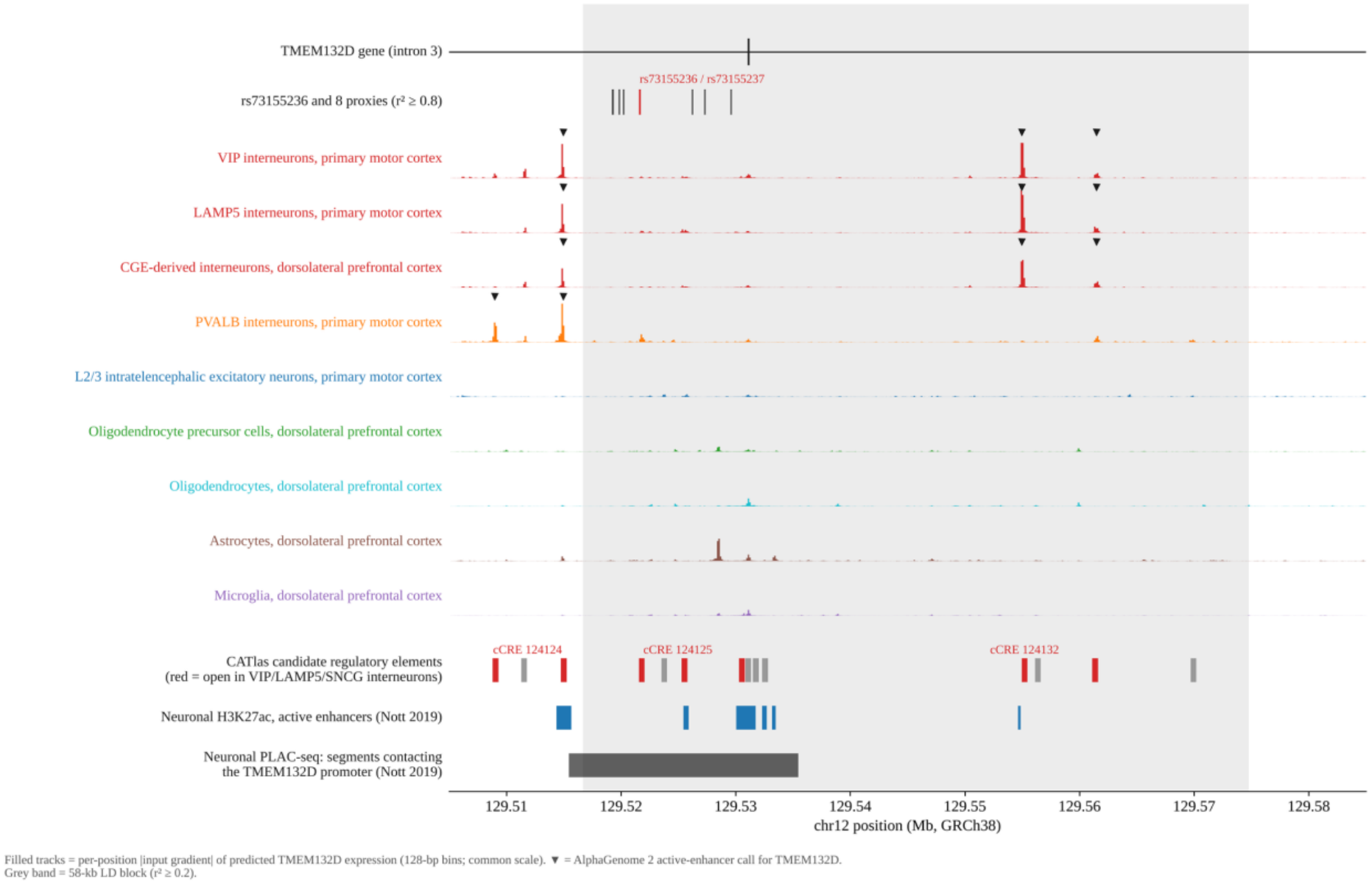
AlphaGenome-2 predictions across the rs73155236 haplotype block. Filled tracks show the contribution of each position (absolute input gradient in 128-bp bins, common scale) to predicted *TMEM132D* expression in representative brain cell types; triangles mark active-enhancer calls for *TMEM132D*. Lower tracks show the CATlas cCREs (red, accessible in *VIP, LAMP5* or *SNCG* interneurons), neuronal H3K27ac peaks and the neuronal PLAC-seq segments that contact the *TMEM132D* promoter.^18^ Strong *TMEM132D* enhancer calls were restricted to interneurons, at cCRE_124124 (at the start of the promoter-contacting segments) and cCRE_124132; the weak calls made in other cell types (L6 intratelencephalic and whole-brain glutamatergic neurons and OPCs; ≤ 1.5-fold above the threshold) are listed in Supplementary Table 6. Grey band, 58-kb LD block (r² ≥ 0.2).

**Supplementary Figure 15.**
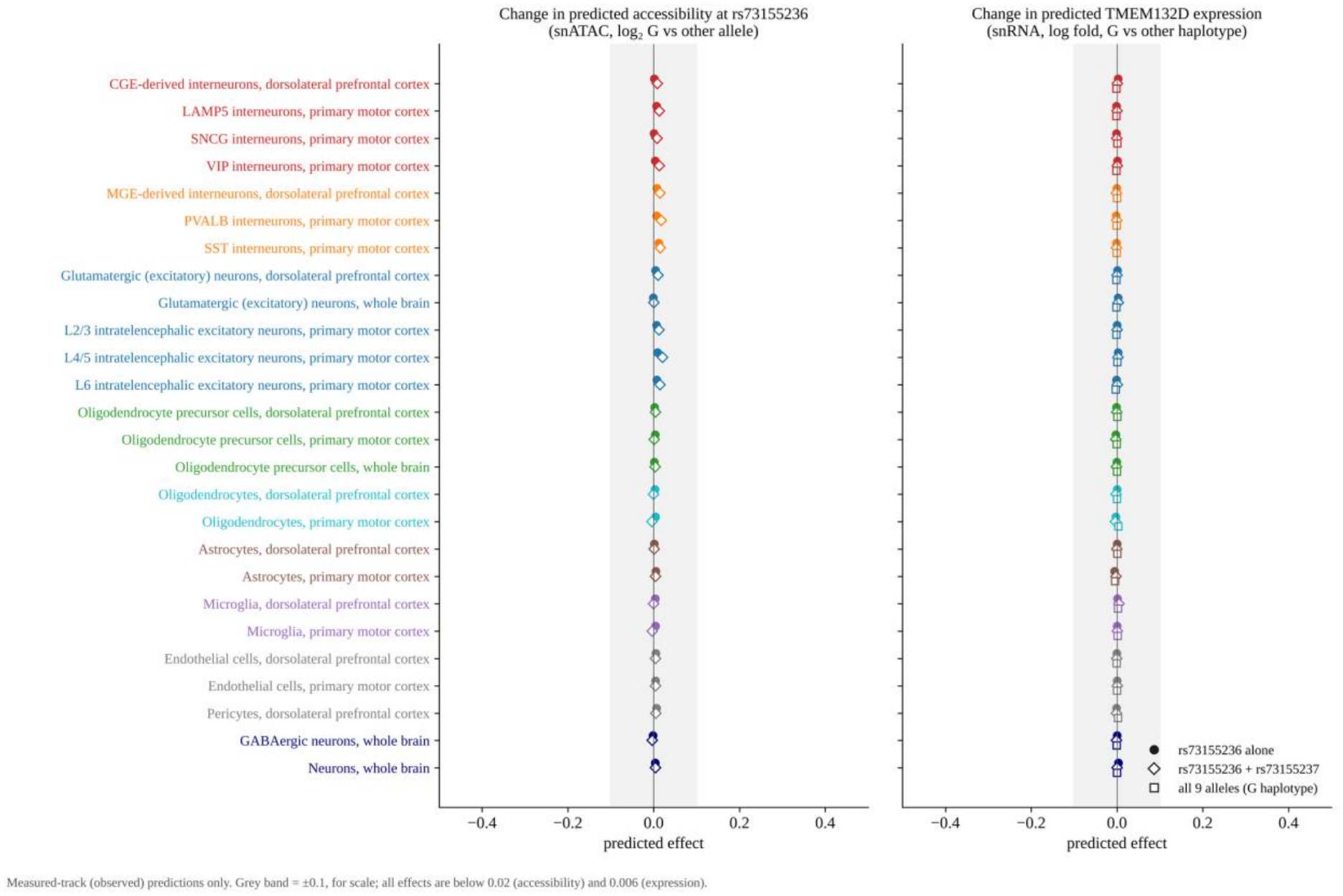
Predicted effects of the FDG-PET-associated alleles (AlphaGenome-2). Change in predicted chromatin accessibility at rs73155236 (left; single-nucleus ATAC-seq, log₂ ratio of the G-haplotype to the other allele) and in predicted *TMEM132D* expression (right; single-nucleus RNA-seq, log fold change) in each brain cell type, for rs73155236-G alone (circles), rs73155236-G with rs73155237-T (diamonds) and all nine G-haplotype alleles together (squares; expression only). Predictions use tracks trained on measured data only. The grey band (±0.1) is shown for scale; all predicted effects were below 0.02 for accessibility and 0.006 for expression.

---

**Supplementary Table 1.** GWAS meta-analysis summary statistics for cerebral glucose metabolism in the left angular gyrus regional measure in MEMENTO and ADNI cohorts. The *TMEM132D* locus (lead SNP: rs73155236) showed a borderline association with regional glucose metabolism in the meta-analysis, no association with AD, PET-Aβ, CSF-Aβ, and CSF-pTaus GWASs.

|  |  |  |  |  | **Meta-analysis left angular gyrus** |  | **AD Bellenguez GWAS** |  | **Aβ_PET_GWAS** |  | **CSF_Aβ_GWAS** |  | **CSF_pTau_GWAS** |  |
| **Rsid** | **GRCh37** | **Gene** | **RA\*/OA** | **RAF** | **Beta (SE)** | **P** | **Beta (SE)** | **P** | **Beta (SE)** | **P** | **Beta (SE)** | **P** | **Beta (SE)** | **P** |
|---|---|---|---|---|---|---|---|---|---|---|---|---|---|---|
| rs73155236 | 12:130006171 | TMEM132D | G/A | 0.14 | -0.13 (0.02) | 9.57e-08 | 0.007 (0.01) | 0.56 | 0.007 (0.01) | 0.67 | 0.004 (0.02) | 0.80 | 0.007 (0.02) | 0.67 |

**Supplementary Table 2.** rs73155236 and its proxies (r² ≥ 0.8) at the *TMEM132D* locus: linkage disequilibrium, association, regulatory context and predicted sequence effects.

| **Variant** | **Position, GRCh38** | **Position, GRCh37** | **Alleles (G haplotype/other)** | **MAF (EUR)** | **r<sup>2</sup>** | **D′** | **Meta-analysis P** | **Regulatory context** | **Motifs altered by the G-haplotype allele** | **SpliceAI max Δ** |
|---|---|---|---|---|---|---|---|---|---|---|
| rs12424942 | 129,519,255 | 130,003,800 | A/G | 0.164 | 0.99 | 1.00 | 1.56 × 10<sup>−7</sup> | No cCRE or H3K27ac peak within 1 kb | Breaks RELB; creates RUNX3, ZBTB48, TFAP2A, TFAP2C | 0.01 |
| rs3853782 | 129,519,297 | 130,003,842 | A/G | 0.164 | 0.99 | 1.00 | — | No cCRE or H3K27ac peak within 1 kb | Creates RUNX1 | 0.01 |
| rs7979640 | 129,519,836 | 130,004,381 | C/T | 0.164 | 0.99 | 1.00 | 1.70 × 10<sup>−7</sup> | No cCRE or H3K27ac peak within 1 kb | Breaks RARG, NR2F6, NR2F1, ATF2, CREB1, NR2F2, THRB, NR1H4, NR1H2, ZNF275; creates ZNF142, ZNF460, ERF::SREBF2, RREB1, CTCF, HAND1 | 0.00 |
| rs12422773 | 129,520,206 | 130,004,751 | T/C | 0.164 | 0.99 | 1.00 | 1.70 × 10<sup>−7</sup> | No cCRE or H3K27ac peak within 1 kb | Creates FOXE1 | 0.00 |
| **rs73155236** | **129,521,626** | **130,006,171** | **G/A** | **0.163** | **1.00** | **1.00** | **9.57 × 10<sup>−8</sup>** | **Within cCRE_124125 (chr12:129,521,554–129,522,053), accessible in VIP interneurons** | **Breaks IRF7, IRF1; creates DMRTB1** | **0.01** |
| rs73155237 | 129,521,633 | 130,006,178 | T/C | 0.164 | 0.99 | 1.00 | 1.33 × 10<sup>−7</sup> | Within cCRE_124125 (chr12:129,521,554–129,522,053), accessible in VIP interneurons | None (scored jointly with rs73155236) | 0.01 |
| rs4759959 | 129,526,229 | 130,010,774 | C/T | 0.163 | 0.82 | 0.90 | 9.10 × 10<sup>−7</sup> | 338 bp from a neuronal H3K27ac peak | None | 0.00 |
| rs7304410 | 129,527,290 | 130,011,835 | G/C | 0.163 | 0.82 | 0.90 | 4.35 × 10<sup>−7</sup> | No cCRE or H3K27ac peak within 1 kb | Creates ZNF684, ZNF696, TFCP2L1 | 0.00 |
| rs73155255 | 129,529,585 | 130,014,130 | G/A | 0.162 | 0.82 | 0.91 | 2.80 × 10<sup>−7</sup> | 466 bp from a neuronal H3K27ac peak | Breaks SALL3 | 0.00 |

Variants are ordered by position; the lead variant is shown in bold. LD (r<sup>2</sup>, D′) and minor allele frequency (MAF) were estimated in 503 individuals of European ancestry from the 1000 Genomes Project phase 3. Alleles are given as the allele on the rs73155236-G haplotype/the other allele. Meta-analysis P, left angular gyrus GWAS meta-analysis of MEMENTO and ADNI (—, not available). cCRE, candidate cis-regulatory element (single-nucleus ATAC-seq, CATlas; Li et al., 2023<sup>17</sup>); H3K27ac peaks from neurons sorted from human cortex.<sup>18</sup> All nine variants lie within four adjacent 5-kb segments (chr12:129,515,455–129,535,455) that interact with the *TMEM132D* promoter in neurons (PLAC-seq; Nott et al., 2019<sup>18</sup>). Motifs: JASPAR 2026 CORE vertebrate motifs matched (P < 10<sup>−4</sup>) on one allele only; ‘breaks’ and ‘creates’ refer to the allele on the G haplotype; rs73155236 and rs73155237 were scored jointly as a haplotype; full scores are given in Supplementary Table 5. SpliceAI max Δ, largest SpliceAI Δ score within 500 bp (values ≥ 0.2 are generally considered informative)

**Supplementary Table 3.** Association of rs73155236 and its proxies with *TMEM132D* expression and splicing in brain (21 measurements).

| **Dataset** | **Cell type or region** | **Donors** | **P, rs73155236** | **Smallest P among proxies (variant, r<sup>2</sup>)** | **Direction, G haplotype** | **Nominal P < 0.05** |
|---|---|---|---|---|---|---|
| Fujita et al.<sup>10</sup> | Astrocytes | 397 | 0.13 | 0.13 (rs73155236, 1.00) | Higher | No |
| Fujita et al.<sup>10</sup> | Endothelial cells | 305 | 0.13 | 0.13 (rs73155236, 1.00) | Higher | No |
| Fujita et al.<sup>10</sup> | Excitatory neurons | 397 | 0.48 | 0.24 (rs7304410, 0.82) | Lower | No |
| Fujita et al.<sup>10</sup> | Inhibitory neurons | 397 | 0.38 | 0.15 (rs7304410, 0.82) | Higher | No |
| Fujita et al.<sup>10</sup> | Microglia | 395 | 0.74 | 0.45 (rs73155255, 0.82) | Lower | No |
| Fujita et al.<sup>10</sup> | Oligodendrocytes | 396 | 0.26 | 0.26 (rs73155236, 1.00) | Higher | No |
| Fujita et al.<sup>10</sup> | OPCs | 396 | 0.72 | 0.71 (rs73155255, 0.82) | Higher | No |
| Bryois et al.<sup>3</sup> | Excitatory neurons | 192 | 0.46 | 0.46 (rs73155236, 1.00) | Lower | No |
| Bryois et al.<sup>3</sup> | Inhibitory neurons | 192 | 0.010 | 0.008 (rs73155255, 0.82) | Lower | Yes |
| Bryois et al.<sup>3</sup> | OPCs and committed OPCs | 192 | 0.47 | 0.42 (rs73155255, 0.82) | Lower | No |
| Bryois et al.<sup>3</sup> | Pseudobulk | 192 | 0.22 | 0.22 (rs73155236, 1.00) | Lower | No |
| MetaBrain | Cortex | 2,439 | 0.94 | 0.94 (rs73155236, 1.00) | Lower | No |
| MetaBrain | Hippocampus | 168 | 0.017 | 0.010 (rs3853782, 0.99) | Lower | Yes |
| MetaBrain | Basal ganglia | 208 | 0.13 | 0.13 (rs73155236, 1.00) | Higher | No |
| MetaBrain | Cerebellum | 492 | 0.72 | 0.56 (rs4759959, 0.82) | Higher | No |
| MetaBrain | Spinal cord | 108 | 0.72 | 0.72 (rs73155236, 1.00) | Higher | No |
| PsychENCODE | Dorsolateral prefrontal cortex | 1,387 | 0.42 | 0.26 (rs4759959, 0.82) | — | No |
| BrainMeta | Cortex, expression | 2,443 | 0.98 | 0.80 (rs4759959, 0.82) | Higher | No |
| BrainMeta | Cortex, splicing (whole gene) | 2,443 | 0.068 | 0.056 (rs12424942, 0.99) | Higher | No |
| BrainMeta | Cortex, splicing (long intron) | 2,443 | 0.035 | 0.035 (rs3853782, 0.99) | Higher | Yes |
| BrainMeta | Cortex, splicing (short intron) | 2,443 | 0.19 | 0.18 (rs3853782, 0.99) | Lower | No |

Bonferroni threshold for 21 measurements, P < 0.05/21 = 2.4 × 10<sup>−3</sup>; no measurement reached it for rs73155236 or any proxy. Direction refers to the effect of the rs73155236-G haplotype on *TMEM132D* expression or splicing (PsychENCODE does not report the tested allele). *TMEM132D* was not tested, owing to low expression, in astrocytes, endothelial cells, microglia, oligodendrocytes and pericytes in Bryois et al.<sup>3</sup> and in arterial tissue and fibroblasts in GTEx; no significant *TMEM132D* QTL was reported in brainSCOPE. OPCs, oligodendrocyte precursor cells.

**Supplementary Tables 4-6** are provided as a separate Excel file (FDG_PET_GWAS_Supplementary_Tables_4-6.xlsx): Supplementary Table 4, association of rs73155236 and its proxies with molecular traits in brain, vascular and immune datasets, and LD with the lead variants of *TMEM132D* QTLs (4a-4e); Supplementary Table 5, transcription-factor binding motifs and SpliceAI predictions (5a-5c); Supplementary Table 6, AlphaGenome-2 predictions (6a-6g).

